# Missed births in the 2020s under different baseline assumptions: estimates of an ongoing exacerbated crisis

**DOI:** 10.64898/2026.12.25.26371466

**Authors:** Michael Levitt, John P.A. Ioannidis

## Abstract

Births in many countries fell after the financial crisis of 2008, and the 2020s brought many reasons for an exacerbated, ongoing crisis: a pandemic and lockdowns, wars, price surges and insecurity. We evaluated how many births were missed in 2020–2024 against the trends of 2008–2019 under diverse baseline assumptions. We evaluated 54 countries in which registered births were at least 95% complete in every year since 2008, with data on births by year of birth and by mother’s age and on the women of each age bracket; together they had 225.2 million births in 2008–2019 and 80.3 million in 2020–2024. We fitted seven baselines to 2008–2019 (flat, linear, two-step, shrunk two-step, damped and two Lee-Carter models). The total fertility rate (TFR) fell after 2019 in all 54 countries, at a median 2.9% a year against 0.8% a year in 2008–2019. Adjusted for the number and age of women, births were 3.1% to 9.2% below expected, or 2.6 to 8.2 million missed births, depending on baseline. The shortfall was smaller in 2020–2021 (1.6%–5.8%) than in 2022–2024 (4.1%–11.5%). Countries differed markedly, with the largest shortfalls in Hong Kong, Kuwait, Argentina and parts of Eastern Europe. Across 23 European countries, missed births were most prominent among foreign-born mothers. Shortfalls were modestly smaller in countries with higher gross domestic product per capita and more social support. The ongoing crisis of the 2020s has deepened a fall in births that the crisis of 2008 began.

**SIGNIFICANCE STATEMENT:** Fewer births today translate to fewer students, workers and parents for decades. We counted the births missing in 2020–2024 in 54 countries with complete birth registration, against the trends of the decade that followed the financial crisis of 2008. Fertility fell in all 54 countries and fell faster after 2019 than before in 48/54 countries, with 2.6 to 8.2 million births missed, depending on how the earlier trend is carried forward. The fall deepened after the lockdowns ended, was largest in parts of Eastern Europe, East Asia, Latin America and the Gulf, and fell most heavily on births to immigrant mothers in Europe. An account of the crisis of the 2020s needs to count births as well as deaths.

## INTRODUCTION

Fertility in a population is of paramount importance for public health, societal resilience and future sustainability. In 2021 more than half of the world’s countries had total fertility rates (TFR) below the replacement level of 2.1 that is needed merely to maintain their population (1). In several countries births were already falling since the beginning of the 21st century, if not earlier. Other countries had seen a recovery of fertility that lasted through the early 2000s, but the financial crisis of 2008 was followed by a fall in fertility in many countries (2–5), and in most of the countries that we study TFR fell over 2008–2019. Then, starting in 2020, the world was hit with several major wicked problems that could fuel and exacerbate an ongoing crisis. It began with the COVID-19 pandemic and accompanying lockdowns in 2020, and it widened into war in Ukraine from 2022 and in the Middle East from 2023, a surge in the prices of energy, food and housing, and a general sense of insecurity. The resulting crisis is multi-factorial, as its components overlap in time and their effects on fertility may not be easy to isolate and separate.

Early in the pandemic, demographers expected fewer births (6), and the first counts confirmed a dip in births conceived during the first lockdowns, which were born in late 2020 and early 2021 (7–9). Births then recovered in 2021 in many countries, with a baby bump in the USA (10), before falling again from 2022 (11,12). A recent study of 26 high-income countries found a TFR 0.8% above trend in the two pandemic years and 3.5% below it for births conceived after February 2022 (13), supporting a pattern of what the authors called ‘polycrisis’.

Most of these studies rest on one baseline, or at most two: e.g., the same month a year earlier, a seasonal time-series model, or a straight line fitted to a few years before 2020 (8,9,13). One study of 18 countries, which related unexpected births in 2022–2024 to excess deaths, compared a ten-year linear projection with a two-year mean and found very different shortfalls across countries (14). Plach and colleagues note that their five-year window is arbitrary and that a straight line carried several years forward can give implausible values (13). For deaths, we and others have shown that baseline choices strongly affect estimates of pandemic excess mortality (15–18). There is no reason to expect births to behave differently. When fertility is already falling, a flat baseline and a trend baseline could give very different estimates of missed births.

Evaluating fertility changes requires attention to some additional data considerations. Birth registration is incomplete in many countries, and in some countries a birth is counted when it is registered, not when it occurs, which moves births between months and years. The number of births also depends on the number of women of childbearing age and on their ages, which changed substantially in the 2020s in several countries through migration and refugees. Missed births can therefore reflect counting artifacts or population changes, rather than declining fertility.

Here we aimed to measure the presence, size and character of fertility decline in the 2020s against the background of the 2008–2019 crisis, in countries with the most reliable data. We asked four questions. Was there a further fall after 2019? How much does its size depend on the assumptions behind the baseline? Were some countries hit harder than others, and did any escape? And were births to foreign-born and native-born mothers affected differently? We separate 2020–2021, when the pandemic and lockdowns dominated, from subsequent years, when the multifactorial crisis widened.

## METHODS

### Countries and completeness

We use consistently the term “country” to include both traditional countries and territories (e.g., Taiwan or Puerto Rico); the countries analyzed and their sources are listed in Supplementary Table S1. Starting from 237 countries and territories in the United Nations World Population Prospects 2024 (WPP) (19), we applied five rules sequentially (Supplementary Figure S1, Supplementary Table S2): >3,000 births in every year from 2000 to 2021 (48 countries excluded); birth registration reported as at least 90% complete by the United Nations Statistics Division or UNICEF (20,21) (67 countries excluded); registered births at least 95% of the births estimated by WPP every year from 2008 to 2021 (64 countries excluded); annual births counted by year of birth, not year of registration (1 country excluded); and births by mother’s age and women by age in 5-year age brackets for every year, with final data to at least 2023 (3 countries excluded). WPP figures after 2021 are partly modeled, and we did not exclude any country based on modeled completeness ratios.

The 54 eligible countries include 28 in Europe, 6 in East Asia, 8 in Central and Latin America and 12 elsewhere. Of these, 46 have complete data from 2000. The other 8 are left out of descriptions for 2000–2008. Details and peculiarities for the data in some countries appear in Supplementary Text.

As of December 22, 2026, every country has released data at least to include 2024, and thus 2020–2024 represents our primary analysis. We report 2025 as a separate year for 37 countries that have released data.

### Births and women

Births by year of birth and by mother’s age, and women by age, came from Eurostat (22), the Human Fertility Database (HFD) (23), the United Nations Demographic Yearbook (20) and national statistical offices (Supplementary Table S1, Supplementary Text).

We used births in seven 5-year groups of mother’s age, 15–19 to 45–49 (the very few births under 15 counted in 15–19 and those over 49 in 45–49), and the number of women in each group. The age-specific fertility rate (ASFR) is births divided by women, and TFR is 5 times the sum of the seven rates. Where monthly data exist, births summed over the age groups match the monthly series within 0.3% in every country and year with final data.

### Baseline models

Every baseline was fitted to the natural logarithm of an annual series (births, each of the seven ASFRs, or TFR) in 2008–2019, separately for each country, and projected forward; working with logarithms makes the trends proportional, so that countries of different size and fertility can be compared. We chose 2008 as the start because the financial crisis of that year marked a change in fertility in most countries (2,3,5), so the baseline captures the post-crisis effects during 2008–2019, and the question becomes whether the 2020s were even worse. The models make different assumptions, and we give none of them precedence. Fa holds the mean level in 2017–2019 flat, a reference that we also used previously for excess deaths (24). Ta carries forward the least-squares line through 2008–2019. TTa is a two-step trend model previously developed for mortality (18): a line is fitted through the centered 5-year moving slopes and carried to 2019. It gives the slope in 2019 and its rate of change (the slope-of-slopes), and the projection follows that slope and its rate of change. To avoid extremes, projected values are held between 0.4 and 2.5 times the level of 2019. STTa shrinks each country’s two-step slope and slope-of-slopes toward the regional mean, weighted by total population in 2019, with weight √(B/Bmax), where B is the number of births of that age group in the window and Bmax the largest B in the region. The regions are Europe, East Asia and Central and Latin America; the other 12 countries are too few or too different in each region to pool; thus, they keep their own two-step trend. D80 is a damped trend (25): the line through 2015–2019 gives the level and the slope in 2019, and the slope fades by 20% a year.

We also fitted the Lee-Carter model (26,27), a classic method for forecasting rates by age, built for mortality and later applied to fertility, to the seven ASFRs. The one-factor model (LC1) describes the logarithm of each age-specific rate as a fixed age profile plus a single time index that moves all ages together, each age by its own amount: log ASFR(g,t) = a(g) + b(g)k(t). In fertility the one index mostly captures the shift of births to older ages, with rates falling at young ages and rising at older ages. The two-factor model (LC2) adds a second index, so that the level of fertility and its timing can change separately. Both were fitted by Poisson maximum likelihood (28), with the number of women as the exposure, and each index was projected forward as a random walk with drift, the mean yearly change between 2008 and 2019, starting from the observed rates of 2019.

For each baseline, expected births adjusted for women are the expected ASFR of each age group times the observed number of women, summed over the groups; this removes changes in the number and age of women from the comparison.

For a secondary monthly analysis, we evaluated the 34 countries with available monthly births by date of birth; monthly expected births are the annual expected births times the number of days in the month over 365.25, times a seasonal index, the mean share of each month in 2010– 2019.

### Outcomes and periods

We report three annual outcomes: births unadjusted, births adjusted for women by age, and TFR. Analyses using monthly births are secondary. The percent difference between observed and expected births is 100 × (observed / expected − 1); missed births are expected minus observed. Pooled values sum observed and expected births over countries. For TFR-based estimates, the expected births of each country and year are its observed births times the ratio of expected-to-observed TFR. The main period runs from January 2020 to December 2024 with available data on all 54 countries. We also report separately on 2020–2021 (the years of the pandemic and lockdowns), 2022–2024, and (for 37 countries) 2025.

### Three main epochs

To describe the major differences across three epochs separated by the crisis milestones, we fitted a least-squares line to the logarithm of TFR in 2000–2008, 2008–2019 and 2019–2024 for each country. The slope of the logarithm is the proportional change per year, so a country with TFR=1.2 and one with TFR=2.0 that both fall by 2% a year have the same slope, while a slope of TFR itself would make the second look faster. We grouped countries by the year of their highest TFR in 2000–2019: before 2004, 2004–2012 and 2013 or later.

### Native-born and foreign-born mothers

For 23/28 European countries, Eurostat gives births by mother’s country of birth and age, and women by country of birth and age (29). Germany, Switzerland, Poland, Slovakia, and the United Kingdom were excluded because of incomplete data. The fitting window begins in 2008 for Austria, Spain and Iceland, in 2009 for eight countries and in 2010–2014 for the rest. We added the USA, with births by mother’s birthplace from the national birth files (30) and women by birthplace from the American Community Survey (31), both from 2014; Australia, with births by mother’s country of birth (by year of registration) and women by country of birth (32); and Japan, split by nationality (33). Births of unknown origin were spread in proportion. We fitted Fa, Ta, TTa, STTa and D80 to each age group and origin by Poisson regression of births, with women as the exposure, so that groups with few births carry little weight; STTa applies shrinkage within the European countries. For Canada (birthplace) (34), Chile (35) and South Korea (nationality) (36), only births are available, and we fitted Fa, Ta, TTa and D80 to births alone (for Chile, whose data begin in 2014, the window is too short for TTa).

For the USA we also counted births in the past year per 1,000 women aged 15–49 by years since arrival, using data from the American Community Survey (31).

### Gross domestic product, happiness and social support

We correlated each country’s median difference across the seven baselines for births adjusted for women in 2020–2024 with its gross domestic product (GDP) per capita in 2019, its mean in 2020–2024, and its percent change between 2019 and 2024, using both nominal and purchasing power parity (PPP) values from the World Bank (37). We used both Pearson and Spearman correlations. For Taiwan, which the World Bank does not cover, GDP data came from the International Monetary Fund (38). For Réunion and French Guiana nominal GDP per capita came from the regional accounts of the French statistical office (39), converted to US dollars through the ratio to the GDP per capita of France. No PPP values exist for these two departments or for Cuba, and Cuba has nominal values only to 2020. The change of GDP at current prices includes inflation, so we also used the change at constant prices.

We also correlated the median difference across the seven baselines for births adjusted for women in 2020–2024 with each country’s score for overall happiness (life evaluation, on a scale of 0 to 10) and its score for social support in the World Happiness Report of 2019 (surveys of 2016–2018) and of 2024 (surveys of 2021–2023) (40,41). Social support is the share of people who say that they have relatives or friends to count on in times of trouble. The reports do not cover Cuba, French Guiana, Puerto Rico and Réunion; the report of 2019 has no social support score for Qatar, and the report of 2024 does not cover Qatar.

### Software

All analyses were performed using Python scripts developed iteratively with assistance from Claude, Anthropic. The model served as a coding assistant: the investigators specified the analytical requirements, reviewed the code and validated results through multiple cross-checks, including verifying that births summed over age groups agree with the monthly totals (within 0.3% for final data), that our TFR agrees with the published TFR in the countries where we compared them (most of the countries; within 1% in most years, and by up to 5% where definitions differ, as in Japan, South Korea, Hungary, Poland and Czechia), that every country’s series is continuous across changes of source, and that pooled totals equal the sums of the country values. The final scripts are deterministic and reproducible; they will be provided with the key data in a public repository at publication.

## RESULTS

### Fertility fell after 2019 in every country

TFR rose in 2000–2008 in 30 of the 46 countries with sufficiently complete data in that epoch (median +0.7% a year), fell in 2008–2019 in 34 of 54 (median −0.8% a year) and fell in 2019–2024 in all 54 (median −2.9% a year). TFR fell faster in 2019–2024 than in 2008–2019 in 48 countries (Figure 1, Supplementary Table S3; Supplementary Figures S2 and S3 show the TFR of each country with each baseline).

**Figure 1.**
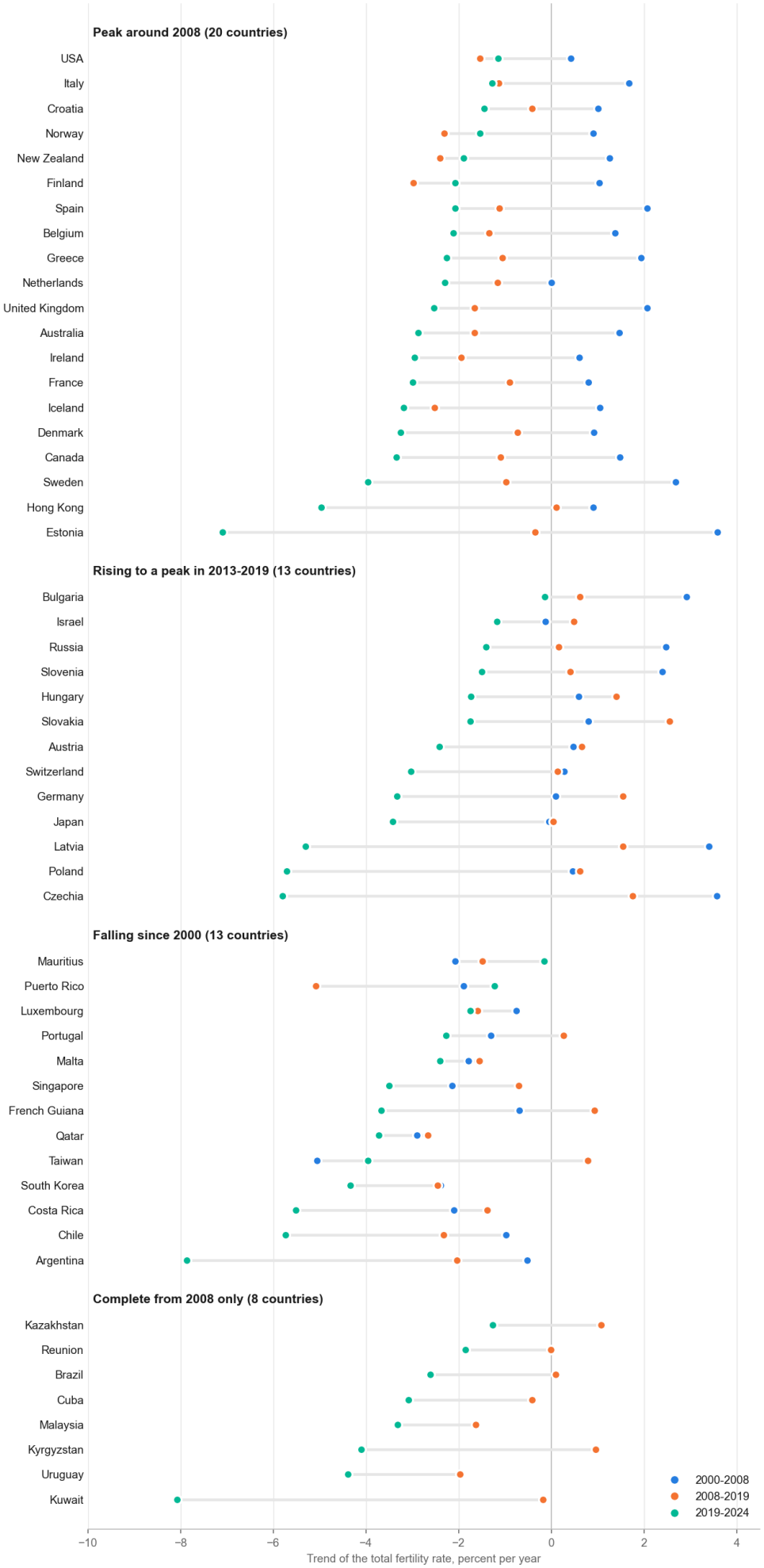
Trend of the total fertility rate (TFR) in three epochs for each of the 54 countries: 2000–2008, 2008–2019 and 2019–2024, as the slope of a least-squares line through the logarithm of the TFR, in percent a year. Each row is a country, with one dot for each epoch. Countries are grouped by the year of their highest TFR in 2000–2019; the 8 countries with sufficiently complete data only from 2008 have no dot for 2000–2008. Slovakia’s 2008–2019 trend uses 2012–2019.

In the 20 countries whose TFR was highest around 2008 (in 2004–2012), it fell by a median 1.2% a year in 2008–2019 and 2.4% a year afterward. In 13 countries TFR reached its highest value in 2013 or later and rose by a median 0.6% a year over 2008–2019. Some of these were not much affected by the financial crisis, and others had strong family support or took in many young migrants in the 2010s. They then fell by a median 2.4% a year after 2019. In 13 countries TFR was highest before 2004; it fell over 2008–2019 in 10 of them (median of the 13, −1.6% a year), and the fall accelerated to a median of 3.7% a year after 2019. The 8 countries with sufficiently complete data only from 2008 were flat on the median in 2008–2019 (−0.1% a year) and fell by 3.2% a year afterward. In all, the TFR trend over 2008–2019 was upward in 20 countries.

The steepest falls after 2019 were in Kuwait (−8.1% a year), Argentina (−7.9% a year), Estonia (−7.1% a year), Czechia (−5.8% a year) and Chile (−5.7% a year). The smallest were in Bulgaria (−0.1%), Mauritius (−0.2%) and the USA (−1.1%).

### Missed births in 2020–2024

In 2020–2024, 80.3 million births were registered in the 54 countries versus 225.2 million in 2008–2019 (average 16.1 versus 18.8 million per year, respectively, a 14.4% decrease). This crude decrease combines falling fertility with changes in the women of reproductive age.

Against the seven baselines and adjusted for the number and age of women, births in 2020–2024 were 3.1% (TTa) to 9.2% (Ta) fewer than expected, or 2.6 to 8.2 million missed births (Table 1). Estimates of missed births with other baselines fall between these extremes: Fa 8.8%, STTa 3.1%, D80 4.4%, LC1 6.2%, LC2 5.6%. Without the adjustment the range is similar for overall missed births, 2.5% to 10.2%. For single countries the adjustment moves 15 to 39 of the 54 countries by 2 percentage points or more, depending on the baseline.

**Table 1.** Pooled difference between observed and expected births, in percent, 2020–2024, for every baseline fitted to 2008–2019; missed births in millions in brackets. Births adjusted for women use the expected age-specific fertility rates and the observed number of women of each age. Data from 54 countries.

| **Baseline** | **Annual births, unadjusted, 2020–2024** | **Adjusted for women, 2020–2024** | **TFR, 2020–2024** | **Adjusted, 2020–2021** | **Adjusted, 2022–2024** | **Adjusted, 2025** |
|---|---|---|---|---|---|---|
| Fa | −10.2 (9.2) | −8.8 (7.7) | −9.1 (8.0) | −5.1 | −11.2 | −12.9 |
| Ta | −9.3 (8.2) | −9.2 (8.2) | −7.8 (6.8) | −5.8 | −11.5 | −13.0 |
| TTa | −2.5 (2.1) | −3.1 (2.6) | −2.8 (2.3) | −1.6 | −4.1 | −8.9 |
| STTa | −2.7 (2.2) | −3.1 (2.6) | −2.9 (2.4) | −1.7 | −4.1 | −7.7 |
| D80 | −4.6 (3.9) | −4.4 (3.7) | −4.1 (3.4) | −1.6 | −6.3 | −8.8 |
| LC1 |  | −6.2 (5.3) | −6.2 (5.3) | −2.7 | −8.6 | −10.9 |
| LC2 |  | −5.6 (4.8) | −5.5 (4.7) | −2.3 | −7.8 | −9.8 |

Fa, flat at the mean of 2017–2019; Ta, linear trend; TTa, two-step trend; STTa, two-step trend shrunk within Europe, East Asia, or Central and Latin America (for the other 12 countries, the country's own two-step trend); D80, damped trend; LC1 and LC2, Lee-Carter with one and two factors, fitted to the age-specific rates only. 2025: the 37 countries that have published it. TFR, total fertility rate; its expected births are the observed births of each country and year times the ratio of expected to observed TFR.

The shortfall was smaller in 2020–2021 (1.6% to 5.8%) than in 2022–2024 (4.1% to 11.5%) under every baseline (Figure 2). Births in 2020 were already 2.1% to 5.9% below expected. In 2021 they came close to the two-step and damped baselines (TTa −0.7%, D80 −1.1%), though not to the flat one (Fa −5.1%). From 2022 the shortfall grew each year, to 5.3%– 14.0% in 2024. In the 37 countries that have published 2025 data, it was 7.7%–13.0% in 2025, against 7.9%–12.4% in 2024 for the same countries. The monthly series of 34 countries shows the impact of the first lockdown more sharply (Supplementary Figure S4): births in March to November 2020 were 2.2% to 5.2% below expected, and births in December 2020 to February 2021, conceived during the first lockdowns, 5.5% to 9.0% below expected values.

**Figure 2.**
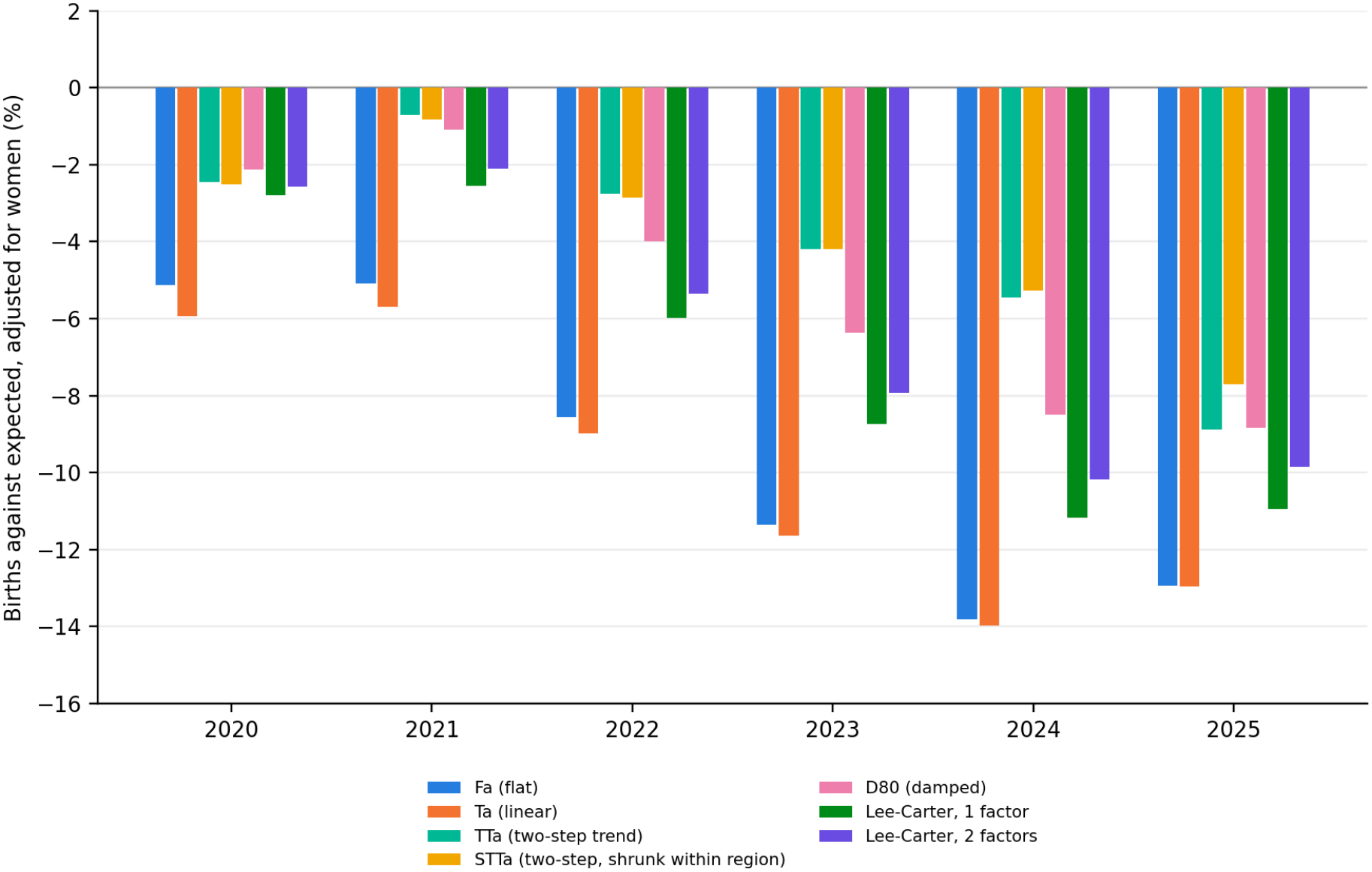
Pooled difference between observed and expected births adjusted for women by age, by year, for every baseline fitted to 2008–2019. The bars for 2025 cover the 37 countries that have published 2025 data.

### Differences across countries

Across countries, the median of the seven baselines ranged from a shortfall of 26.0% in Hong Kong to an excess of 7.4% in Puerto Rico in 2020–2024 against the baselines of 2008– 2019 (Table 2, Figure 3; Supplementary Table S4 gives every baseline). The largest shortfalls, each at least 15%, were in Hong Kong, Kuwait, Estonia, Argentina, Latvia, Poland and Kyrgyzstan. In 27 countries births were below expected under every baseline, and only in Kazakhstan were they above expected under every baseline. Countries without estimated shortfalls still had decreases in TFR post-2019 (it fell in all of them). Most are countries whose fertility was already falling so fast in 2008–2019 that a trend baseline expected a further fall at least as large. Kazakhstan is one exception: its TFR rose until 2021 and fell only afterward.

**Table 2.** Median of the seven baselines of the difference between observed and expected births adjusted for women by age, in percent, for each country in 2020–2024, 2020–2021 and 2022–2024, with the TFR in 2019 and 2024. Countries are sorted by the median for 2020–2024, down the left half and then down the right half. Supplementary Table S4 gives every baseline.

| **Country** | **TFR 2019 → 2024** | **Median 2020–24** | **2020–21** | **2022–24** | **Country** | **TFR 2019 → 2024** | **Median 2020–24** | **2020–21** | **2022–24** |
|---|---|---|---|---|---|---|---|---|---|
| Hong Kong | 1.07 → 0.85 | −26.0 | −22.2 | −28.5 | Uruguay | 1.49 → 1.20 | −6.0 | −2.6 | −8.4 |
| Kuwait | 2.09 → 1.49 | −19.2 | −6.0 | −26.8 | Slovenia | 1.61 → 1.52 | −5.3 | −1.1 | −8.2 |
| Estonia | 1.67 → 1.17 | −16.5 | −4.6 | −24.3 | Israel | 3.04 → 2.87 | −5.2 | −2.6 | −6.9 |
| Argentina | 1.83 → 1.20 | −16.5 | −11.0 | −20.4 | France | 1.83 → 1.58 | −4.9 | −1.2 | −7.4 |
| Latvia | 1.61 → 1.23 | −15.9 | −5.9 | −21.2 | Russia | 1.48 → 1.39 | −4.8 | −1.2 | −7.4 |
| Poland | 1.49 → 1.14 | −15.5 | −6.2 | −21.9 | United Kingdom | 1.59 → 1.40 | −3.5 | −1.4 | −4.9 |
| Kyrgyzstan | 3.27 → 2.59 | −15.4 | −11.0 | −18.2 | Ireland | 1.69 → 1.47 | −3.5 | +1.3 | −6.3 |
| Taiwan | 1.05 → 0.88 | −14.5 | −8.0 | −18.5 | Qatar | 1.73 → 1.47 | −3.5 | −0.9 | −5.8 |
| Costa Rica | 1.63 → 1.21 | −14.5 | −10.3 | −17.4 | Belgium | 1.61 → 1.45 | −2.9 | −0.2 | −4.6 |
| Czechia | 1.77 → 1.36 | −13.7 | −0.6 | −21.9 | Hungary | 1.51 → 1.39 | −2.5 | +4.0 | −6.7 |
| Chile | 1.47 → 1.05 | −12.2 | −9.9 | −13.8 | Bulgaria | 1.75 → 1.71 | −2.4 | −0.6 | −3.7 |
| South Korea | 0.89 → 0.73 | −12.0 | −8.8 | −14.3 | Netherlands | 1.57 → 1.43 | −2.1 | +2.2 | −4.9 |
| Germany | 1.57 → 1.36 | −10.3 | −1.1 | −16.1 | Malta | 1.15 → 1.02 | −1.5 | +0.9 | −3.0 |
| Portugal | 1.43 → 1.27 | −9.8 | −5.8 | −12.3 | Réunion | 2.35 → 2.11 | −1.3 | +0.9 | −3.2 |
| French Guiana | 3.80 → 3.10 | −8.9 | −1.9 | −13.4 | Mauritius | 1.41 → 1.44 | −1.3 | +0.7 | −2.6 |
| Brazil | 1.72 → 1.49 | −8.8 | −5.5 | −11.1 | Croatia | 1.54 → 1.46 | −1.2 | +3.7 | −4.7 |
| Japan | 1.31 → 1.11 | −8.0 | −2.6 | −11.7 | Australia | 1.64 → 1.43 | −0.8 | +2.9 | −3.2 |
| Slovakia | 1.57 → 1.45 | −7.5 | −0.3 | −12.4 | USA | 1.70 → 1.59 | −0.8 | −1.7 | −0.2 |
| Denmark | 1.70 → 1.47 | −7.3 | −0.7 | −11.6 | Italy | 1.26 → 1.18 | −0.5 | 0.0 | −0.8 |
| Spain | 1.23 → 1.10 | −7.2 | −5.1 | −8.4 | Greece | 1.34 → 1.24 | −0.3 | +5.6 | −4.5 |
| Singapore | 1.14 → 0.97 | −7.0 | −1.5 | −10.7 | Luxembourg | 1.34 → 1.26 | +0.2 | +3.8 | −2.1 |
| Malaysia | 1.89 → 1.55 | −6.7 | −5.1 | −7.8 | Norway | 1.54 → 1.45 | +0.5 | +1.8 | −0.5 |
| Cuba | 1.57 → 1.24 | −6.5 | −5.1 | −7.6 | New Zealand | 1.71 → 1.56 | +0.5 | +1.3 | −0.3 |
| Switzerland | 1.49 → 1.29 | −6.4 | +0.4 | −10.7 | Iceland | 1.79 → 1.57 | +0.7 | +5.8 | −3.0 |
| Austria | 1.47 → 1.32 | −6.4 | −1.8 | −9.4 | Kazakhstan | 2.91 → 2.80 | +2.3 | +9.5 | −2.5 |
| Sweden | 1.72 → 1.44 | −6.4 | −0.5 | −10.4 | Finland | 1.35 → 1.26 | +6.8 | +9.2 | +5.1 |
| Canada | 1.48 → 1.26 | −6.3 | −1.7 | −9.2 | Puerto Rico | 1.00 → 0.92 | +7.4 | +1.6 | +11.9 |

Baselines as in Table 1. In Mauritius the TFR of 2024 is above that of 2019, although the trend fitted to 2019–2024 is −0.2% a year (Supplementary Table S3).

**Figure 3.**
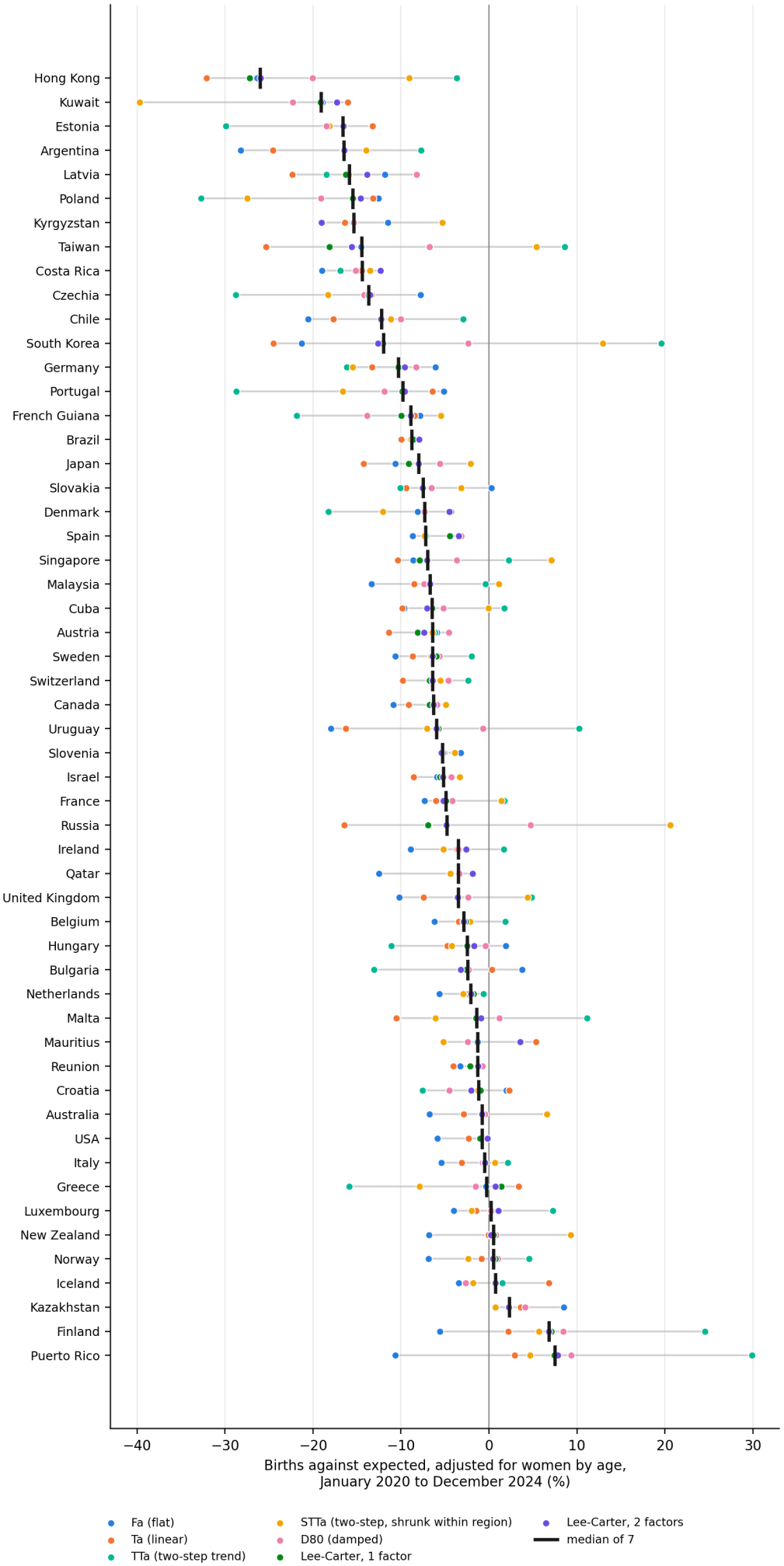
Difference between observed and expected births adjusted for women by age, 2020–2024, for each country. Each colored dot is one of the seven baselines and the black bar is their median; countries are sorted by the median. For the 12 countries outside the three regions, STTa is the country’s own two-step trend and its dot lies under TTa.

### Mother origin

In the 23 European countries with available data, foreign-born mothers had 22.9% of births in 2019. In 2020–2024, births to foreign-born mothers were 10.0% (D80) to 11.8% (Ta) below expected under all five baselines, while births to native-born mothers ranged from 5.2% below (Fa) to 0.9% above (STTa) (Figure 4, Supplementary Table S5). Under D80, foreign-born mothers had 23.3% of the births and 58.4% of the missed births. The two groups also differ in timing: births to native-born mothers were close to expected in 2020–2021 (D80 +1.1%) and fell only from 2022, while births to foreign-born mothers were already 5.3% below expected in 2020–2021 and 12.9% below in 2022–2024.

**Figure 4.**
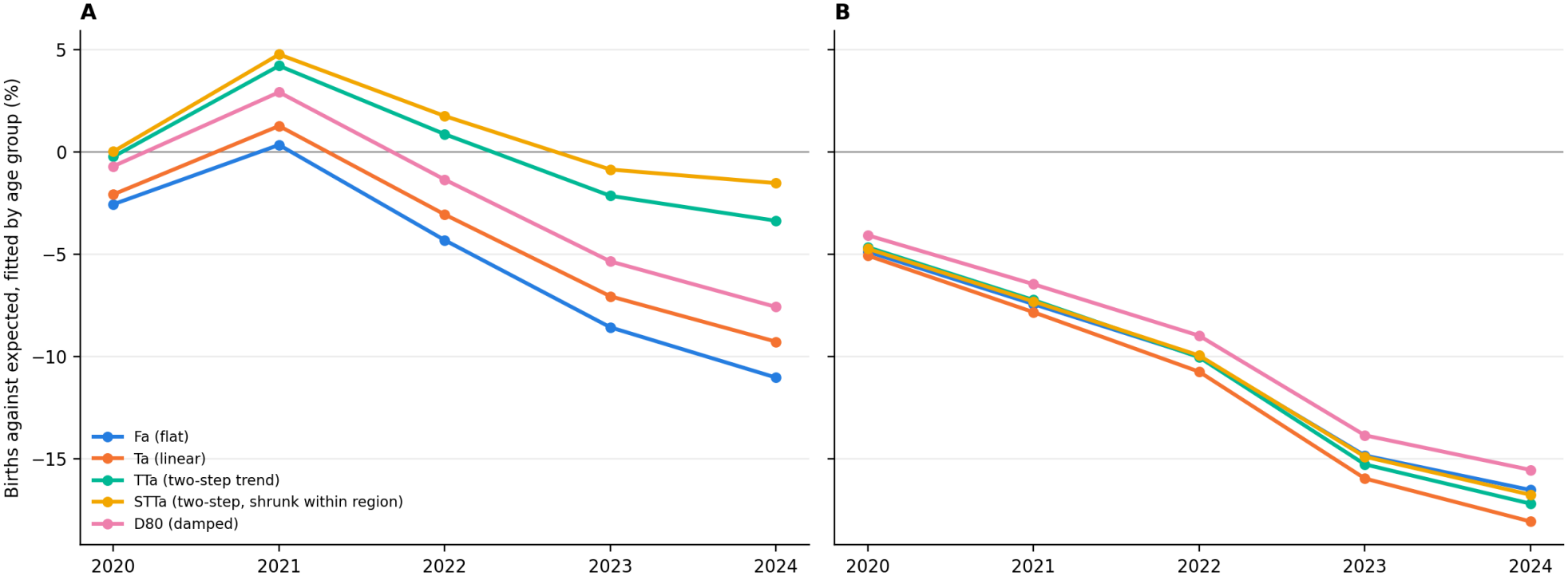
Births to native-born (A) and foreign-born (B) mothers in 23 European countries pooled, difference from expected by year, for the five baselines, fitted by Poisson regression for each 5-year age group with the number of women of each origin as the exposure. Germany, Switzerland, Poland, the United Kingdom and Slovakia are excluded (see Methods).

At the same time the foreign-born share of women aged 15–49 grew quickly in several countries, from 6.8% in 2019 to 13.8% in 2024 in Czechia, mostly with the arrival of refugees from Ukraine in 2022, and from 28.4% to 39.7% in Malta, where it had been rising steadily since 2010 (11.0%). Outside Europe the pattern differs. Under D80, births to foreign-born mothers in the USA were 2.7% above expected and births to native-born mothers 1.1% below expected; in Australia the figures were −1.4% and −0.9%. In Japan, births to foreign nationals were 1.2% above expected and births to Japanese nationals 5.7% below expected. With births alone, births to foreign-born mothers in Canada were 5.4% below expected (native-born −1.0%), and births to foreign nationals in South Korea 19.5% below expected (Korean nationals +0.2%). Chile’s births to foreign mothers surged with migration from Venezuela in 2014–2019, so no trend through those years can serve as a reliable baseline. Based on data on time of arrival, in the USA, women who had arrived less than 5 years earlier had 79 births per 1,000 a year in 2019 and 76 in 2024, against 50 and 49 for native-born women, so recent arrivals raised births there.

### Gross domestic product, happiness and social support

Countries with a higher GDP per capita in 2019 had slightly smaller shortfalls. The correlation with nominal GDP per capita was r=0.29 (p=0.03; Spearman rho=0.30, p=0.03), and with GDP at PPP it was r=0.21 (p=0.14) (Supplementary Table S6, Supplementary Figure S5). Using the mean GDP of 2020–2024 gave similar results (nominal r=0.30, PPP r=0.23). The change in GDP per capita between 2019 and 2024 was not associated with the shortfall, whether nominal (r=−0.07, p=0.61), at PPP (r=0.15, p=0.30) or at constant prices (r=0.03, p=0.83). The logarithm of GDP fitted no better (nominal r=0.29, PPP r=0.24).

Happier countries also had smaller shortfalls. With the overall happiness score of the World Happiness Report of 2019, the correlation was r=0.34 (p=0.02; rho=0.29, p=0.04), and with the score of 2024 it was r=0.33 (p=0.02; rho=0.25, p=0.09). With the social support score of the 2019 report it was r=0.36 (p=0.01; rho=0.45, p=0.001), the strongest of the correlations.

Countries with stronger social support lost fewer births, both in 2020–2021 (rho=0.53) and in 2022–2024 (rho=0.42). With the social support score of 2024 the correlation was r=0.31, p=0.03 (rho=0.20, p=0.16).

## DISCUSSION

In 54 countries with highly complete data on births, fertility fell after 2019 in every country and it fell faster than in the crisis years of 2008–2019 in 48 of them. Across all these countries combined, the average annual births in 2020–2024 were 14.4% lower than the average annual births in 2008–2019. The decline reflected changes in both the population structure of women in reproductive age and fertility. Adjusted for the number and age of women, still 2.6 to 8.2 million births were further missed in 2020–2024, 3.1% to 9.2% of those expected, depending on the baseline assumptions used. The shortfall was modest in 2020–2021 during the acute pandemic crisis but grew each year from 2022. It was largest in countries as diverse as Hong Kong, Kuwait, Argentina, and Eastern European countries. In Europe in particular, it fell mostly on foreign-born mothers.

The two crises of 2008 and of the 2020s differ. The financial crisis of 2008 divided countries: fertility fell in most but rose in 20. In some of these the postponement of births to later ages was coming to an end (42,43); others might have escaped a severe recession (2,3,5) or had strong family support (44,45). The crisis of the 2020s apparently spared none of the countries that we studied; countries where fertility had risen in 2008–2019 fell about as fast as the rest. That second crisis, with multi-factorial features (46) rather than a single major financial backlash, was superimposed on the residual aftermaths of the first. Countries that had seemed resilient were no longer resilient.

The timing of the shortfall in the 2020s argues against a simple postponement. Births conceived in the first lockdowns fell sharply, and births in 2021 came close to the two-step and damped baselines, as other authors have described (8,10). Had the pandemic only delayed births, most of the delayed births would be expected by 2023 or 2024. Instead, the shortfall grew after the major lockdowns ended, in the years of inflation (11), war and insecurity (13). Based on data so far for 37 countries, the shortfall in 2025 was even slightly larger than in 2024 under six of the seven baselines. It is difficult, if not impossible, to separate the effect of multiple socioeconomic causes for their impact on births across all these countries. Socioeconomic risk factors often co-exist and exert a cumulative impact for major outcomes such as deaths (47), and even higher complexity may hold true also for births. It is also likely that each country and region had a unique combination of adverse factors and they also varied in the policies they used to buttress fertility. The largest falls were documented in East Asia, where fertility was already among the lowest in the world; in countries close to the war in Ukraine; and in Latin America and the Gulf, which previous analyses of missed births in high-income countries (8,11,13) barely covered. Previous analyses of non-high-income countries had covered the early part of the pandemic (1,48), while the largest shortfalls in births have been more recent.

In Europe, births to foreign-born mothers were most affected. Part of this may reflect changes in who the foreign-born women are. Many women who fled Ukraine in 2022 arrived without their partners (49,50), increasing the number of foreign-born women while adding few births. In the USA the effect went in the opposite direction: births to foreign-born mothers fell when the borders closed in 2020–2021 and then rose with new immigration, to above expected over the five years. Recent arrivals in the USA have far higher fertility than native-born women.

Estimates of missed births depend substantially on what baseline assumptions are used. Fa gives a large shortfall estimate, because it estimates missed births against a counterfactual of constant fertility. Fa measures the loss against the recent past, not against a trend. Ta gives a slightly larger shortfall estimate, and Lee-Carter comes next, because their trends span the whole window, including the years of rising fertility in countries where it rose. The two-step and damped trends follow the slope of the last years before 2020 and give the smallest shortfall estimates. All seven baseline models eventually agree on the direction and on the worsening of missed births after 2021.

The link between missed births and national wealth seems modest at best. Richer countries lost slightly less. Fertility has been reported to recover at the highest levels of development (51,52), but a study of 18 countries found the opposite sign for births after the pandemic (14). The correlations between GDP measures and missed births that we documented are not prominent, and the growth of GDP between 2019 and 2024 showed no association at all with the shortfall. Happier countries also lost fewer births, and the clearest association was with social support just before the crisis: where more people had someone to count on, fewer births were missed. This may mean that the support of family and friends buffers births in insecure times, as social trust did in Italy during the recession that followed 2008 (53). These correlations are modest, they rest on about 50 countries and several comparisons, and wealth, happiness and social support are correlated among themselves and with many other socioeconomic factors, and they may just be proxies for other more important features. Other differences between countries, such as family policy, housing, migration and nearness to war, are likely to matter as well.

Several limitations and caveats should be discussed. First, the window of 2008–2019 contains a rise in fertility in 20 countries, and the trend baselines carry part of that rise forward. Second, one may question whether the crisis period of interest should start in January 2020 or later. For example, births in 2020 were mostly conceived before the pandemic, but the pandemic and lockdown measures also affected stillbirths and access to obstetric care even in the early part of 2020 (54–56). Third, some of the data for 2024 are provisional or approximated (see Supplementary text), but this is unlikely to have affected our estimates materially. Fourth, Singapore and Hong Kong are analyzed on their resident populations, which WPP does not count separately, so their completeness rests on their own registers. Fifth, the mother origin analyses rest on shorter windows, starting between 2008 and 2014, on definitions that mix birthplace and nationality, and on a foreign-born population whose make-up changed. Sixth, we describe associations, not causes, and the correlations with GDP, happiness and social support are ecological.

Finally, our focus on countries with complete data leaves out most of the world’s countries, where birth registration is more erratic. One analysis of global data to 2021 (1) claimed a global decline of the TFR, with further declines projected to 2100, but accurate data would be needed to reach firm conclusions on whether the rate of decline is also accelerating more globally, as we have observed for most of the countries in our analysis. Despite their shortcomings, the currently available estimates for the two countries with the largest populations in the world show declines in TFR from 2019 to 2024: from 2.12 to 1.96 in India and from 1.50 to 1.01 in China (19).

Acknowledging these sources of complexity, we argue that the crisis of the 2020s has lowered fertility in every country with sufficiently complete birth registration data that we could study, and this shortfall has been superimposed on top of the protracted fall that followed the crisis of 2008. How many births were missed depends on how the past is projected forward, by a factor of about three between the different baselines, but the direction of the change and its deepening after 2021 remain robust observations. These births will be missing from schools and workplaces for decades, and they belong in any account of the wider health, societal, and sustainability costs of the 2020s. The course of this wicked problem needs continued monitoring and a quest for effective interventions for its reversal.

## Data Availability

All data and processing computer codes are available online in Github

https://github.com/michaellevitt/missed-births-2020s

## Data and code availability

The code, the processed tables of births and women by age for the 54 countries, the results and the figures will be released in a public repository with an archived DOI at publication, and are available from the authors on request. The data come from the public sources listed in Supplementary Table S1.

## ACKNOWLEDGMENTS

None.

## SUPPLEMENTARY DATA

Supplementary Data has two files. The workbook gives every outcome, baseline and country for each span and each year 2020–2025, with observed, expected and missed births, the trends of the three epochs, and the GDP, happiness and social support values of each country with their correlations. The exclusion file lists the 237 countries and territories of WPP 2024 with the first rule each fails.

### SUPPLEMENTARY TEXT: Details and peculiarities for data in specific countries

Brazil, Kazakhstan, Kuwait, Kyrgyzstan, Réunion and Uruguay pass the 95% rule only from 2008, and Cuba and Malaysia pass it from 2000 but lack births by mother’s age in some of the earlier years. Mongolia, the one country excluded at the fourth rule, publishes births only by year of registration. Argentina’s annual totals are by year of birth, but its births by mother’s age are published only by year of registration, so we split each year’s total with the age shares of the births registered that year. Singapore is analyzed as births to resident mothers (citizens and permanent residents) and resident women, because WPP also counts the non-resident population, up to 1.7 million people in 2008–2021 and mostly foreign workers, who rarely give birth there. Hong Kong is analyzed as the resident population of its Census and Statistics Department, which excludes foreign domestic helpers and the births in Hong Kong to Mainland mothers whose spouses are not Hong Kong residents. France means metropolitan France throughout, except in the analysis by mother’s country of birth, where the Eurostat tables include the overseas departments.

The United Kingdom combines England and Wales, counted by year of birth, with Scotland and Northern Ireland, counted by year of registration within 3 to 6 weeks of the birth. Slovakia counted births abroad to its residents until 2011 and not from 2012, a break of about 10% of births, so its baseline is fitted to 2012–2019. Puerto Rico’s births come from the national birth files of the USA. For Kuwait the women by age are WPP estimates, and for Argentina, Costa Rica, Cuba, Kazakhstan, Kyrgyzstan, Qatar and Russia the national estimates of women by age are filled in some years with WPP estimates scaled to the national level.

We also corrected problems found in checking: the HFD double-counts Arab Christian births in Israel in 2010–2016 by about 1.2%, so Israel’s births were scaled to the official annual totals; Chile’s births were scaled to the totals that include late registrations; the HFD series for Sweden runs 0.6% to 1.1% above the official count in 2000–2008 and was replaced by Eurostat; Hungary’s births by age were taken from the Hungarian statistical office, which counts births in Hungary as its monthly series does; and in Ireland, where registration offices closed for part of 2020, the births by age registered in 2020 were scaled to the count of births by date of birth in that year.

Where final data for 2024 were not yet released (Argentina, Malaysia, New Zealand, Uruguay, Chile) we used the provisional figures. For Chile, provisional births by age were scaled from 154,441 to 155,123, the total of its statistical office that allows for late registration. Australia’s births by year of birth are as published; they will still grow slightly with late registrations. Russia stopped publishing birth statistics in 2025, so its 2024 births are the preliminary total of its statistical office times the 2023 ratio of final to preliminary births (0.9995), split by mother’s age with the shares of 2023. Provisional data for 2025 were used for Costa Rica, Ireland, Italy, Mauritius and Uruguay (Supplementary Table S1).

In the origin analyses, the Canadian tables of births by birthplace were read from archived copies of the official tables.

Censuses often revise a population without revising the years before, so the number of women steps at the census. We found and removed 15 such breaks in Europe, one in Israel and three among the other countries (Malaysia at its census of 2020, Costa Rica in 2015 and Argentina in 2014). For each age group, the step is the change in the number of women in the break year minus the mean of the changes in the year before and the year after. The women of each year between the previous census and the break were then multiplied by the step raised to the fraction of that interval already elapsed, so that the factor goes from 1 at the previous census to the full step just before the break: the earlier series joins the later one without a step, and the previous census count is unchanged. For Germany we used the statistical office’s own recalculation of 2011–2021 on the census of 2022 (1). For Mauritius the statistical office has already revised the women of 2012–2021 to its census of 2022, so no step remains at that census; a step of 0.6% in 2012 was too small to treat as a break and was left.

---

**Figure S1.**
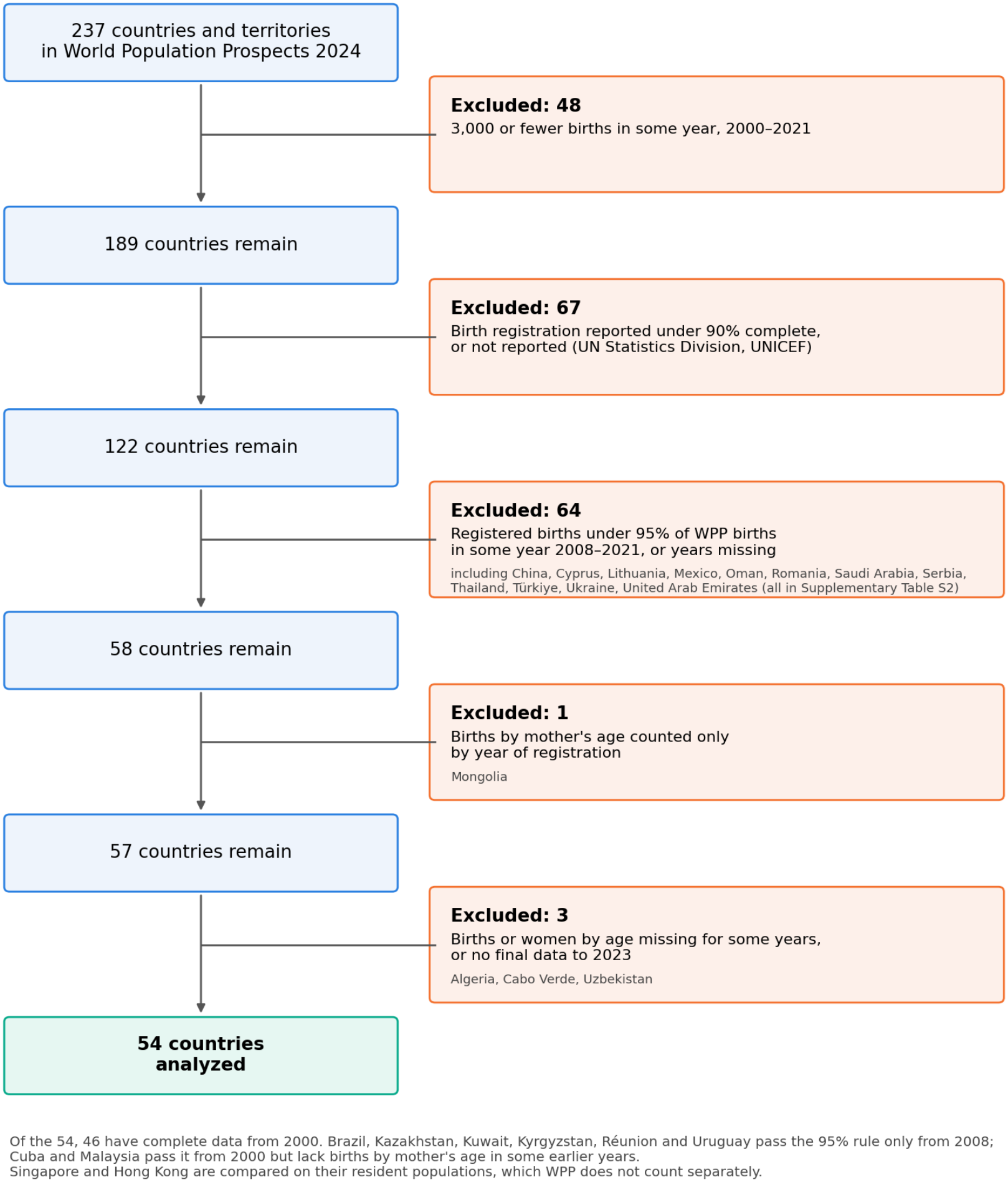
From the 237 countries and territories in World Population Prospects 2024 to the 54 countries analyzed. Each country is counted at the first rule it fails. Supplementary Table S2 names the countries excluded at the last three rules.

**Table S1.** Countries analyzed, sources, region for STTa, and the last year of data. Monthly births are by date of birth (34 countries); births by mother’s age and women by age give the age-specific rates.

| **Country** | **Region (STTa)** | **Monthly births** | **Births by age and women** | **Last year** |
|---|---|---|---|---|
| Argentina | Central and Latin America |  | DEIS; INDEC (UN Demographic Yearbook); WPP | 2024 |
| Australia | own trend | HFD; ABS | ABS, by year of birth | 2024 |
| Austria | Europe | Eurostat | Eurostat | 2025 |
| Belgium | Europe | Eurostat | Eurostat | 2024 |
| Brazil | Central and Latin America |  | SINASC (DATASUS); IBGE | 2025 |
| Bulgaria | Europe | Eurostat | Eurostat | 2025 |
| Canada | own trend | HFD | Statistics Canada | 2024 |
| Chile | Central and Latin America | HFD; INE | INE | 2024 |
| Costa Rica | Central and Latin America |  | INEC; UN Demographic Yearbook; WPP | 2025 |
| Croatia | Europe | HFD | Eurostat | 2024 |
| Cuba | Central and Latin America |  | UN Demographic Yearbook; WPP | 2024 |
| Czechia | Europe | HFD | Eurostat | 2025 |
| Denmark | Europe | Eurostat | Eurostat | 2025 |
| Estonia | Europe | HFD | Eurostat | 2025 |
| Finland | Europe | Eurostat | Eurostat | 2025 |
| France | Europe | HFD | INSEE | 2025 |
| French Guiana | Central and Latin America |  | Eurostat (regional); INSEE | 2024 |
| Germany | Europe | HFD | Eurostat; Destatis | 2025 |
| Greece | Europe | Eurostat | Eurostat | 2025 |
| Hong Kong | East Asia |  | C&SD | 2025 |
| Hungary | Europe | HFD; KSH | KSH; Eurostat | 2025 |
| Iceland | Europe | Eurostat | Eurostat | 2025 |
| Ireland | Europe | HFD | Eurostat | 2025 |
| Israel | own trend | HFD; CBS totals | UN Demographic Yearbook | 2024 |
| Italy | Europe | Eurostat | Eurostat | 2025 |
| Japan | East Asia | MHLW | MHLW; Statistics Bureau | 2025 |
| Kazakhstan | own trend |  | UN Demographic Yearbook; WPP | 2025 |
| Kuwait | own trend |  | CSB; WPP (women) | 2024 |
| Kyrgyzstan | own trend |  | UN Demographic Yearbook; NSC; WPP | 2025 |
| Latvia | Europe | HFD | Eurostat | 2025 |
| Luxembourg | Europe | Eurostat | Eurostat | 2025 |
| Malaysia | East Asia |  | UN Demographic Yearbook; DOSM | 2024 |
| Malta | Europe | Eurostat | Eurostat | 2024 |
| Mauritius | own trend |  | Statistics Mauritius | 2025 |
| Netherlands | Europe | HFD | Eurostat | 2025 |
| New Zealand | own trend | HFD; Stats NZ | Stats NZ | 2024 |
| Norway | Europe | Eurostat | Eurostat | 2025 |
| Poland | Europe | Eurostat | Eurostat | 2025 |
| Portugal | Europe | Eurostat | Eurostat | 2025 |
| Puerto Rico | Central and Latin America |  | NCHS; Census Bureau | 2025 |
| Qatar | own trend |  | PSA; UN Demographic Yearbook; WPP | 2024 |
| Réunion | own trend |  | Eurostat (regional); INSEE | 2024 |
| Russia | own trend |  | Rosstat; WPP | 2024 |
| Singapore | East Asia |  | SingStat; ICA | 2025 |
| Slovakia | Europe |  | Eurostat | 2024 |
| Slovenia | Europe | HFD | Eurostat | 2025 |
| South Korea | East Asia | HFD; KOSIS | KOSIS | 2025 |
| Spain | Europe | Eurostat | Eurostat | 2025 |
| Sweden | Europe | Eurostat; HFD | Eurostat | 2025 |
| Switzerland | Europe | Eurostat | Eurostat | 2025 |
| Taiwan | East Asia |  | Ministry of the Interior | 2025 |
| United Kingdom | Europe |  | ONS; NRS; NISRA | 2025 |
| Uruguay | Central and Latin America |  | MSP microdata; INE | 2025 |
| USA | own trend | HFD; NCHS | NCHS; Census Bureau | 2025 |

ABS, Australian Bureau of Statistics; C&SD, Census and Statistics Department (Hong Kong); CBS, Central Bureau of Statistics (Israel); CSB, Central Statistical Bureau (Kuwait); DEIS, Dirección de Estadísticas e Información en Salud (Argentina); DOSM, Department of Statistics Malaysia; HFD, Human Fertility Database; IBGE, Instituto Brasileiro de Geografia e Estatística; ICA, Immigration and Checkpoints Authority (Singapore); INDEC, Instituto Nacional de Estadística y Censos (Argentina); INE, Instituto Nacional de Estadísticas (Chile) or Instituto Nacional de Estadística (Uruguay); INEC, Instituto Nacional de Estadística y Censos (Costa Rica); INSEE, Institut national de la statistique et des études économiques (France); KOSIS, Korean Statistical Information Service; KSH, Hungarian Central Statistical Office; MHLW, Ministry of Health, Labour and Welfare (Japan); MSP, Ministerio de Salud Pública (Uruguay); NCHS, National Center for Health Statistics (USA); NISRA, Northern Ireland Statistics and Research Agency; NRS, National Records of Scotland; NSC, National Statistical Committee (Kyrgyzstan); ONS, Office for National Statistics; PSA, Planning and Statistics Authority (Qatar); SINASC, Sistema de Informações sobre Nascidos Vivos (Brazil); WPP, World Population Prospects 2024 (women by age in some years, scaled to the national level). Provisional or approximated years: Argentina, Chile, Malaysia, New Zealand, Russia and Uruguay 2024; Costa Rica, Ireland, Italy, Mauritius and Uruguay 2025. Poland 2025: the statistical office's women are on a basis 3.9% above Eurostat's, so the women of 2024 were carried forward by their own trend. Kyrgyzstan 2020–2025: births are published in five age groups, and mothers aged 35 and over were split with the shares of 2017–2019.

**Table S2.** Countries excluded at the last three rules of Supplementary Figure S1, with the reason and, for the 14 years 2008–2021, the lowest ratio of registered births to WPP births, the number of years under 95% and the number of years with no registered total. For the 15 countries screened only on 2010–2019, the lowest ratio of those years is given. The 48 countries with 3,000 or fewer births in some year and the 67 with registration reported under 90% complete are listed in the exclusion file of the Supplementary Data.

| **Country** | **Rule failed** | **Detail** |
|---|---|---|
| Albania | Under 95% of WPP births in 2008–2021, or years missing | lowest 90.8% in 2010–2019 (2015) |
| Algeria | Births or women by age missing | lowest 98.2% (2013); no year under 95% |
| Armenia | Under 95% of WPP births in 2008–2021, or years missing | lowest 92.6% (2013); 2 years under 95% |
| Azerbaijan | Under 95% of WPP births in 2008–2021, or years missing | lowest 86.7% in 2010–2019 (2017) |
| Bahrain | Under 95% of WPP births in 2008–2021, or years missing | lowest 90.9% (2021); 4 years under 95%; 1 year with no total |
| Barbados | Under 95% of WPP births in 2008–2021, or years missing | lowest 69.3% (2021); 9 years under 95% |
| Belarus | Under 95% of WPP births in 2008–2021, or years missing | lowest 99.5% (2018); no year under 95%; 2 years with no total |
| Belize | Under 95% of WPP births in 2008–2021, or years missing | lowest 91.1% (2017); 2 years under 95%; 7 years with no total |
| Bolivia | Under 95% of WPP births in 2008–2021, or years missing | lowest 93.1% (2019); 1 year under 95%; 13 years with no total |
| Bosnia and Herzegovina | Under 95% of WPP births in 2008–2021, or years missing | lowest 90.8% (2008); 3 years under 95% |
| Botswana | Under 95% of WPP births in 2008–2021, or years missing | lowest 73.2% in 2010–2019 (2017) |
| Brunei Darussalam | Under 95% of WPP births in 2008–2021, or years missing | lowest 94.9% (2018); 1 year under 95% |
| Cabo Verde | Births or women by age missing | lowest 103.2% (2011); no year under 95% |
| Cambodia | Under 95% of WPP births in 2008–2021, or years missing | lowest 56.8% (2019); 1 year under 95%; 13 years with no total |
| China | Under 95% of WPP births in 2008–2021, or years missing | lowest 85.0% (2012); 8 years under 95% |
| Colombia | Under 95% of WPP births in 2008–2021, or years missing | lowest 86.4% (2021); 2 years under 95%; 12 years with no total |
| Congo | Under 95% of WPP births in 2008–2021, or years missing | lowest 62.5% (2014); 1 year under 95%; 13 years with no total |
| Cyprus | Register covers only the government-controlled area | lowest 65.9% (2017); 14 years under 95% |
| Djibouti | Under 95% of WPP births in 2008–2021, or years missing | lowest 55.0% (2020); 2 years under 95%; 12 years with no total |
| Egypt | Under 95% of WPP births in 2008–2021, or years missing | lowest 88.5% (2008); 6 years under 95% |
| El Salvador | Under 95% of WPP births in 2008–2021, or years missing | lowest 87.8% in 2010–2019 (2010) |
| French Polynesia | Under 95% of WPP births in 2008–2021, or years missing | lowest 93.4% (2015); 4 years under 95% |
| Gabon | Under 95% of WPP births in 2008–2021, or years missing | no registered totals found |
| Georgia | Under 95% of WPP births in 2008–2021, or years missing | lowest 93.6% (2019); 6 years under 95% |
| Guadeloupe | Under 95% of WPP births in 2008–2021, or years missing | lowest 86.2% (2018); 5 years under 95% |
| Guatemala | Under 95% of WPP births in 2008–2021, or years missing | lowest 89.7% in 2010–2019 (2010) |
| Honduras | Under 95% of WPP births in 2008–2021, or years missing | lowest 82.3% (2016); 1 year under 95%; 13 years with no total |
| Iran | Under 95% of WPP births in 2008–2021, or years missing | lowest 90.7% (2020); 3 years under 95% |
| Iraq | Under 95% of WPP births in 2008–2021, or years missing | lowest 89.5% (2020); 1 year under 95%; 13 years with no total |
| Jamaica | Under 95% of WPP births in 2008–2021, or years missing | lowest 94.4% (2013); 3 years under 95% |
| Jordan | Under 95% of WPP births in 2008–2021, or years missing | lowest 78.8% (2020); 12 years under 95% |
| Lebanon | Under 95% of WPP births in 2008–2021, or years missing | lowest 87.8% (2014); 2 years under 95%; 7 years with no total |
| Libya | Under 95% of WPP births in 2008–2021, or years missing | lowest 171.0% (2021); no year under 95%; 12 years with no total |
| Lithuania | Under 95% of WPP births in 2008–2021, or years missing | lowest 90.8% (2019); 5 years under 95% |
| Macao | Under 95% of WPP births in 2008–2021, or years missing | lowest 93.8% (2010); 1 year under 95% |
| Maldives | Under 95% of WPP births in 2008–2021, or years missing | lowest 94.2% in 2010–2019 (2011) |
| Martinique | Under 95% of WPP births in 2008–2021, or years missing | lowest 92.3% (2020); 6 years under 95% |
| Mayotte | Under 95% of WPP births in 2008–2021, or years missing | lowest 86.5% (2014); 1 year under 95%; 6 years with no total |
| Mexico | Under 95% of WPP births in 2008–2021, or years missing | lowest 93.7% in 2010–2019 (2013) |
| Moldova | Under 95% of WPP births in 2008–2021, or years missing | lowest 75.4% in 2010–2019 (2010) |
| Mongolia | Births by age by year of registration | lowest 98.6% (2010); no year under 95% |
| Montenegro | Under 95% of WPP births in 2008–2021, or years missing | lowest 91.5% (2008); 7 years under 95% |
| Morocco | Under 95% of WPP births in 2008–2021, or years missing | lowest 93.6% in 2010–2019 (2018) |
| New Caledonia | Under 95% of WPP births in 2008–2021, or years missing | lowest 91.2% (2008); 8 years under 95% |
| North Korea | Under 95% of WPP births in 2008–2021, or years missing | lowest 100.2% (2008); no year under 95%; 13 years with no total |
| North Macedonia | Under 95% of WPP births in 2008–2021, or years missing | lowest 92.9% (2008); 12 years under 95% |
| Oman | Under 95% of WPP births in 2008–2021, or years missing | lowest 98.8% (2017); no year under 95%; 9 years with no total |
| Palestine | Under 95% of WPP births in 2008–2021, or years missing | lowest 94.5% in 2010–2019 (2019) |
| Panama | Under 95% of WPP births in 2008–2021, or years missing | lowest 89.3% (2010); 6 years under 95% |
| Paraguay | Under 95% of WPP births in 2008–2021, or years missing | lowest 68.9% (2020); 2 years under 95%; 12 years with no total |
| Philippines | Under 95% of WPP births in 2008–2021, or years missing | lowest 68.4% in 2010–2019 (2011) |
| Romania | Under 95% of WPP births in 2008–2021, or years missing | lowest 91.5% (2008); 3 years under 95% |
| Sao Tome and Principe | Under 95% of WPP births in 2008–2021, or years missing | lowest 68.6% in 2010–2019 (2019) |
| Saudi Arabia | Under 95% of WPP births in 2008–2021, or years missing | lowest 76.2% (2016); 12 years under 95%; 2 years with no total |
| Serbia | Under 95% of WPP births in 2008–2021, or years missing | lowest 94.4% (2011); 1 year under 95% |
| South Africa | Under 95% of WPP births in 2008–2021, or years missing | lowest 78.1% in 2010–2019 (2016) |
| Sri Lanka | Under 95% of WPP births in 2008–2021, or years missing | lowest 86.7% (2021); 2 years under 95% |
| Suriname | Under 95% of WPP births in 2008–2021, or years missing | lowest 85.2% in 2010–2019 (2010) |
| Syria | Under 95% of WPP births in 2008–2021, or years missing | no registered totals found |
| Tajikistan | Under 95% of WPP births in 2008–2021, or years missing | lowest 78.3% (2021); 13 years under 95% |
| Thailand | Under 95% of WPP births in 2008–2021, or years missing | lowest 85.9% (2021); 6 years under 95%; 7 years with no total |
| Trinidad and Tobago | Under 95% of WPP births in 2008–2021, or years missing | lowest 89.5% (2019); 5 years under 95%; 2 years with no total |
| Tunisia | Under 95% of WPP births in 2008–2021, or years missing | lowest 92.1% (2020); 1 year under 95% |
| Türkiye | Under 95% of WPP births in 2008–2021, or years missing | lowest 91.7% in 2010–2019 (2018) |
| Turkmenistan | Under 95% of WPP births in 2008–2021, or years missing | no registered totals found |
| Ukraine | Under 95% of WPP births in 2008–2021, or years missing | lowest 86.9% (2020); 7 years under 95% |
| United Arab Emirates | Under 95% of WPP births in 2008–2021, or years missing | lowest 98.7% (2020); no year under 95%; 9 years with no total |
| Uzbekistan | Births or women by age missing | lowest 96.9% (2017); no year under 95% |

**Table S3.** The three main epochs: TFR in 2000, 2008, 2019 and 2024, and the trend of the TFR in each epoch (percent a year), by country. The 2000 values and 2000–2008 trends are left blank for the 8 countries with sufficiently complete data only from 2008. Japan’s TFR in 2000 and its trend in 2000–2008 are for Japanese nationals only (98.7% of Japan’s births in 2008); Croatia’s series starts in 2001; Slovakia’s trend for 2008–2019 uses 2012–2019. Brazil, Kazakhstan, Kuwait, Kyrgyzstan, Réunion and Uruguay pass the 95% rule only from 2008; Cuba and Malaysia lack births by mother’s age in some years before 2008.

| **Country** | **Group (year of highest TFR)** | **TFR 2000** | **TFR 2008** | **TFR 2019** | **TFR 2024** | **2000–2008** | **2008–2019** | **2019–2024** |
|---|---|---|---|---|---|---|---|---|
| Argentina | falling since 2000 (2000) | 2.47 | 2.40 | 1.83 | 1.20 | −0.5 | −2.0 | −7.9 |
| Australia | peak around 2008 (2007) | 1.80 | 1.97 | 1.64 | 1.43 | +1.5 | −1.7 | −2.9 |
| Austria | rising to 2013–2019 (2016) | 1.37 | 1.41 | 1.47 | 1.32 | +0.5 | +0.7 | −2.4 |
| Belgium | peak around 2008 (2010) | 1.67 | 1.84 | 1.61 | 1.45 | +1.4 | −1.3 | −2.1 |
| Brazil | complete from 2008 only |  | 1.75 | 1.72 | 1.49 |  | +0.1 | −2.6 |
| Bulgaria | rising to 2013–2019 (2019) | 1.33 | 1.60 | 1.75 | 1.71 | +2.9 | +0.6 | −0.1 |
| Canada | peak around 2008 (2008) | 1.51 | 1.70 | 1.48 | 1.26 | +1.5 | −1.1 | −3.3 |
| Chile | falling since 2000 (2000) | 2.03 | 1.91 | 1.47 | 1.05 | −1.0 | −2.3 | −5.7 |
| Costa Rica | falling since 2000 (2000) | 2.32 | 1.97 | 1.63 | 1.21 | −2.1 | −1.4 | −5.5 |
| Croatia | peak around 2008 (2009) |  | 1.56 | 1.54 | 1.46 | +1.0 | −0.4 | −1.5 |
| Cuba | complete from 2008 only |  | 1.59 | 1.57 | 1.24 |  | −0.4 | −3.1 |
| Czechia | rising to 2013–2019 (2019) | 1.16 | 1.52 | 1.77 | 1.36 | +3.6 | +1.7 | −5.8 |
| Denmark | peak around 2008 (2008) | 1.77 | 1.89 | 1.70 | 1.47 | +0.9 | −0.7 | −3.3 |
| Estonia | peak around 2008 (2008) | 1.35 | 1.73 | 1.67 | 1.17 | +3.6 | −0.3 | −7.1 |
| Finland | peak around 2008 (2010) | 1.72 | 1.84 | 1.35 | 1.26 | +1.0 | −3.0 | −2.1 |
| France | peak around 2008 (2010) | 1.88 | 1.99 | 1.83 | 1.58 | +0.8 | −0.9 | −3.0 |
| French Guiana | falling since 2000 (2000) | 3.94 | 3.56 | 3.80 | 3.10 | −0.7 | +0.9 | −3.7 |
| Germany | rising to 2013–2019 (2016) | 1.40 | 1.40 | 1.57 | 1.36 | +0.1 | +1.5 | −3.3 |
| Greece | peak around 2008 (2009) | 1.28 | 1.50 | 1.34 | 1.24 | +1.9 | −1.1 | −2.3 |
| Hong Kong | peak around 2008 (2012) | 1.03 | 1.06 | 1.07 | 0.85 | +0.9 | +0.1 | −5.0 |
| Hungary | rising to 2013–2019 (2019) | 1.33 | 1.38 | 1.51 | 1.39 | +0.6 | +1.4 | −1.7 |
| Iceland | peak around 2008 (2009) | 2.08 | 2.19 | 1.79 | 1.57 | +1.1 | −2.5 | −3.2 |
| Ireland | peak around 2008 (2008) | 1.89 | 2.07 | 1.69 | 1.47 | +0.6 | −1.9 | −2.9 |
| Israel | rising to 2013–2019 (2017) | 2.94 | 2.92 | 3.04 | 2.87 | −0.1 | +0.5 | −1.2 |
| Italy | peak around 2008 (2010) | 1.27 | 1.44 | 1.26 | 1.18 | +1.7 | −1.1 | −1.3 |
| Japan | rising to 2013–2019 (2015) | 1.37 | 1.35 | 1.31 | 1.11 | −0.1 | 0.0 | −3.4 |
| Kazakhstan | complete from 2008 only |  | 2.59 | 2.91 | 2.80 |  | +1.1 | −1.3 |
| Kuwait | complete from 2008 only |  | 2.27 | 2.09 | 1.49 |  | −0.2 | −8.1 |
| Kyrgyzstan | complete from 2008 only |  | 2.74 | 3.27 | 2.59 |  | +1.0 | −4.1 |
| Latvia | rising to 2013–2019 (2016) | 1.24 | 1.59 | 1.61 | 1.23 | +3.4 | +1.5 | −5.3 |
| Luxembourg | falling since 2000 (2000) | 1.74 | 1.59 | 1.34 | 1.26 | −0.8 | −1.6 | −1.8 |
| Malaysia | complete from 2008 only |  | 2.27 | 1.89 | 1.55 |  | −1.6 | −3.3 |
| Malta | falling since 2000 (2000) | 1.67 | 1.43 | 1.15 | 1.02 | −1.8 | −1.6 | −2.4 |
| Mauritius | falling since 2000 (2000) | 1.99 | 1.67 | 1.41 | 1.44 | −2.1 | −1.5 | −0.2 |
| Netherlands | peak around 2008 (2010) | 1.74 | 1.76 | 1.57 | 1.43 | 0.0 | −1.2 | −2.3 |
| New Zealand | peak around 2008 (2008) | 2.00 | 2.18 | 1.71 | 1.56 | +1.3 | −2.4 | −1.9 |
| Norway | peak around 2008 (2009) | 1.86 | 1.95 | 1.54 | 1.45 | +0.9 | −2.3 | −1.5 |
| Poland | rising to 2013–2019 (2017) | 1.36 | 1.42 | 1.49 | 1.14 | +0.5 | +0.6 | −5.7 |
| Portugal | falling since 2000 (2000) | 1.55 | 1.40 | 1.43 | 1.27 | −1.3 | +0.3 | −2.3 |
| Puerto Rico | falling since 2000 (2000) | 2.05 | 1.71 | 1.00 | 0.92 | −1.9 | −5.1 | −1.2 |
| Qatar | falling since 2000 (2001) | 3.00 | 2.43 | 1.73 | 1.47 | −2.9 | −2.7 | −3.7 |
| Réunion | complete from 2008 only |  | 2.46 | 2.35 | 2.11 |  | 0.0 | −1.9 |
| Russia | rising to 2013–2019 (2015) | 1.18 | 1.52 | 1.48 | 1.39 | +2.5 | +0.2 | −1.4 |
| Singapore | falling since 2000 (2000) | 1.60 | 1.28 | 1.14 | 0.97 | −2.1 | −0.7 | −3.5 |
| Slovakia | rising to 2013–2019 (2019) | 1.30 | 1.35 | 1.57 | 1.45 | +0.8 | +2.6 | −1.8 |
| Slovenia | rising to 2013–2019 (2017) | 1.26 | 1.53 | 1.61 | 1.52 | +2.4 | +0.4 | −1.5 |
| South Korea | falling since 2000 (2000) | 1.55 | 1.21 | 0.89 | 0.73 | −2.4 | −2.5 | −4.3 |
| Spain | peak around 2008 (2008) | 1.22 | 1.45 | 1.23 | 1.10 | +2.1 | −1.1 | −2.1 |
| Sweden | peak around 2008 (2010) | 1.55 | 1.90 | 1.72 | 1.44 | +2.7 | −1.0 | −4.0 |
| Switzerland | rising to 2013–2019 (2016) | 1.50 | 1.48 | 1.49 | 1.29 | +0.3 | +0.1 | −3.0 |
| Taiwan | falling since 2000 (2000) | 1.67 | 1.06 | 1.05 | 0.88 | −5.1 | +0.8 | −4.0 |
| United Kingdom | peak around 2008 (2010) | 1.64 | 1.91 | 1.59 | 1.40 | +2.1 | −1.7 | −2.5 |
| Uruguay | complete from 2008 only |  | 1.95 | 1.49 | 1.20 |  | −2.0 | −4.4 |
| USA | peak around 2008 (2007) | 2.05 | 2.07 | 1.70 | 1.59 | +0.4 | −1.5 | −1.1 |

**Table S4.** Difference between observed and expected births adjusted for women by age, in percent, 2020–2024, for each country and baseline, with the median of the seven baselines for 2020–2024, 2020–2021 and 2022–2024. Countries are sorted by the median. The TFR is given in 2019 and 2024; the region is what is used for STTa (E, Europe; A, East Asia; L, Central and Latin America; blank, own trend).

| **Country** | **Region** | **TFR 2019 → 2024** | **Fa** | **Ta** | **TTa** | **STTa** | **D80** | **LC1** | **LC2** | **Median** | **Median 2020–21** | **Median 2022–24** |
|---|---|---|---|---|---|---|---|---|---|---|---|---|
| Hong Kong | A | 1.07 → 0.85 | −26.3 | −32.1 | −3.6 | −9.1 | −20.1 | −27.2 | −26.0 | −26.0 | −22.2 | −28.5 |
| Kuwait |  | 2.09 → 1.49 | −18.9 | −16.1 | −39.7 | −39.7 | −22.3 | −19.2 | −17.3 | −19.2 | −6.0 | −26.8 |
| Estonia | E | 1.67 → 1.17 | −13.3 | −13.2 | −29.9 | −18.1 | −18.4 | −16.5 | −16.5 | −16.5 | −4.6 | −24.3 |
| Argentina | L | 1.83 → 1.20 | −28.2 | −24.5 | −7.7 | −14.0 | −16.5 | −16.5 | −16.4 | −16.5 | −11.0 | −20.4 |
| Latvia | E | 1.61 → 1.23 | −11.8 | −22.4 | −18.5 | −15.9 | −8.2 | −16.3 | −13.9 | −15.9 | −5.9 | −21.2 |
| Poland | E | 1.49 → 1.14 | −12.5 | −13.2 | −32.7 | −27.5 | −19.1 | −15.5 | −14.6 | −15.5 | −6.2 | −21.9 |
| Kyrgyzstan |  | 3.27 → 2.59 | −11.5 | −16.4 | −5.3 | −5.3 | −15.4 | −19.0 | −19.1 | −15.4 | −11.0 | −18.2 |
| Taiwan | A | 1.05 → 0.88 | −14.5 | −25.4 | +8.6 | +5.4 | −6.7 | −18.2 | −15.6 | −14.5 | −8.0 | −18.5 |
| Costa Rica | L | 1.63 → 1.21 | −19.0 | −14.5 | −16.9 | −13.5 | −15.2 | −12.3 | −12.3 | −14.5 | −10.3 | −17.4 |
| Czechia | E | 1.77 → 1.36 | −7.8 | −13.3 | −28.8 | −18.3 | −14.2 | −13.7 | −13.5 | −13.7 | −0.6 | −21.9 |
| Chile | L | 1.47 → 1.05 | −20.5 | −17.7 | −2.9 | −11.2 | −10.0 | −12.2 | −12.3 | −12.2 | −9.9 | −13.8 |
| South Korea | A | 0.89 → 0.73 | −21.3 | −24.5 | +19.6 | +12.9 | −2.3 | −12.0 | −12.6 | −12.0 | −8.8 | −14.3 |
| Germany | E | 1.57 → 1.36 | −6.1 | −13.3 | −16.1 | −15.5 | −8.3 | −10.3 | −9.6 | −10.3 | −1.1 | −16.1 |
| Portugal | E | 1.43 → 1.27 | −5.1 | −6.5 | −28.7 | −16.6 | −11.9 | −9.8 | −9.6 | −9.8 | −5.8 | −12.3 |
| French Guiana | L | 3.80 → 3.10 | −7.8 | −8.5 | −21.8 | −5.5 | −13.9 | −10.0 | −8.9 | −8.9 | −1.9 | −13.4 |
| Brazil | L | 1.72 → 1.49 | −9.0 | −10.0 | −8.8 | −8.8 | −8.0 | −8.6 | −8.0 | −8.8 | −5.5 | −11.1 |
| Japan | A | 1.31 → 1.11 | −10.6 | −14.2 | −2.1 | −2.1 | −5.6 | −9.1 | −8.0 | −8.0 | −2.6 | −11.7 |
| Slovakia | E | 1.57 → 1.45 | +0.3 | −9.4 | −10.1 | −3.2 | −6.6 | −7.5 | −7.5 | −7.5 | −0.3 | −12.4 |
| Denmark | E | 1.70 → 1.47 | −8.1 | −4.4 | −18.2 | −12.0 | −7.3 | −4.3 | −4.5 | −7.3 | −0.7 | −11.6 |
| Spain | E | 1.23 → 1.10 | −8.7 | −7.2 | −7.2 | −7.3 | −3.2 | −4.4 | −3.4 | −7.2 | −5.1 | −8.4 |
| Singapore | A | 1.14 → 0.97 | −8.6 | −10.3 | +2.3 | +7.1 | −3.7 | −7.9 | −7.0 | −7.0 | −1.5 | −10.7 |
| Malaysia | A | 1.89 → 1.55 | −13.3 | −8.5 | −0.4 | +1.1 | −7.4 | −6.7 | −6.7 | −6.7 | −5.1 | −7.8 |
| Cuba | L | 1.57 → 1.24 | −9.6 | −9.8 | +1.7 | 0.0 | −5.2 | −6.5 | −7.0 | −6.5 | −5.1 | −7.6 |
| Switzerland | E | 1.49 → 1.29 | −6.6 | −9.8 | −2.4 | −5.6 | −4.6 | −6.8 | −6.4 | −6.4 | +0.4 | −10.7 |
| Austria | E | 1.47 → 1.32 | −5.9 | −11.4 | −6.1 | −6.4 | −4.6 | −8.1 | −7.4 | −6.4 | −1.8 | −9.4 |
| Sweden | E | 1.72 → 1.44 | −10.6 | −8.7 | −2.0 | −6.6 | −5.7 | −6.0 | −6.4 | −6.4 | −0.5 | −10.4 |
| Canada |  | 1.48 → 1.26 | −10.9 | −9.1 | −4.9 | −4.9 | −5.9 | −6.7 | −6.3 | −6.3 | −1.7 | −9.2 |
| Uruguay | L | 1.49 → 1.20 | −18.0 | −16.3 | +10.2 | −7.0 | −0.7 | −5.8 | −6.0 | −6.0 | −2.6 | −8.4 |
| Slovenia | E | 1.61 → 1.52 | −3.2 | −5.4 | −5.4 | −3.9 | −5.0 | −5.3 | −5.4 | −5.3 | −1.1 | −8.2 |
| Israel |  | 3.04 → 2.87 | −5.9 | −8.6 | −3.3 | −3.3 | −4.3 | −5.6 | −5.2 | −5.2 | −2.6 | −6.9 |
| France | E | 1.83 → 1.58 | −7.3 | −6.0 | +1.7 | +1.4 | −4.2 | −4.9 | −5.2 | −4.9 | −1.2 | −7.4 |
| Russia |  | 1.48 → 1.39 | −6.9 | −16.4 | +20.6 | +20.6 | +4.7 | −6.9 | −4.8 | −4.8 | −1.2 | −7.4 |
| United Kingdom | E | 1.59 → 1.40 | −10.2 | −7.4 | +4.8 | +4.4 | −2.4 | −3.7 | −3.5 | −3.5 | −1.4 | −4.9 |
| Ireland | E | 1.69 → 1.47 | −8.9 | −3.6 | +1.7 | −5.2 | −3.5 | −2.5 | −2.6 | −3.5 | +1.3 | −6.3 |
| Qatar |  | 1.73 → 1.47 | −12.5 | −3.5 | −4.4 | −4.4 | −3.4 | −2.0 | −1.9 | −3.5 | −0.9 | −5.8 |
| Belgium | E | 1.61 → 1.45 | −6.2 | −3.4 | +1.8 | −2.1 | −3.0 | −2.7 | −2.9 | −2.9 | −0.2 | −4.6 |
| Hungary | E | 1.51 → 1.39 | +1.9 | −4.7 | −11.1 | −4.3 | −0.4 | −2.5 | −1.7 | −2.5 | +4.0 | −6.7 |
| Bulgaria | E | 1.75 → 1.71 | +3.8 | +0.3 | −13.1 | −2.4 | −2.3 | −2.6 | −3.2 | −2.4 | −0.6 | −3.7 |
| Netherlands | E | 1.57 → 1.43 | −5.6 | −2.4 | −0.6 | −2.9 | −2.0 | −1.8 | −2.1 | −2.1 | +2.2 | −4.9 |
| Malta | E | 1.15 → 1.02 | −10.4 | −10.5 | +11.1 | −6.1 | +1.2 | −1.5 | −0.9 | −1.5 | +0.9 | −3.0 |
| Réunion |  | 2.35 → 2.11 | −3.3 | −4.0 | −1.3 | −1.3 | −0.7 | −2.2 | −1.3 | −1.3 | +0.9 | −3.2 |
| Mauritius |  | 1.41 → 1.44 | −1.3 | +5.3 | −5.2 | −5.2 | −2.4 | +3.6 | +3.5 | −1.3 | +0.7 | −2.6 |
| Croatia | E | 1.54 → 1.46 | +1.9 | +2.3 | −7.6 | −1.2 | −4.5 | −0.9 | −2.0 | −1.2 | +3.7 | −4.7 |
| Australia |  | 1.64 → 1.43 | −6.7 | −2.9 | +6.6 | +6.6 | −0.4 | −0.9 | −0.8 | −0.8 | +2.9 | −3.2 |
| USA |  | 1.70 → 1.59 | −5.8 | −2.3 | −0.8 | −0.8 | −0.3 | −1.0 | −0.2 | −0.8 | −1.7 | −0.2 |
| Italy | E | 1.26 → 1.18 | −5.4 | −3.1 | +2.1 | +0.7 | −0.7 | −0.5 | −0.4 | −0.5 | 0.0 | −0.8 |
| Greece | E | 1.34 → 1.24 | −0.3 | +3.3 | −15.9 | −7.9 | −1.5 | +1.4 | +0.7 | −0.3 | +5.6 | −4.5 |
| Luxembourg | E | 1.34 → 1.26 | −4.0 | −1.5 | +7.3 | −2.0 | +0.2 | +0.9 | +1.1 | +0.2 | +3.8 | −2.1 |
| Norway | E | 1.54 → 1.45 | −6.9 | −0.8 | +4.6 | −2.4 | +1.0 | +0.7 | +0.5 | +0.5 | +1.8 | −0.5 |
| New Zealand |  | 1.71 → 1.56 | −6.8 | 0.0 | +9.3 | +9.3 | +0.8 | +0.5 | +0.2 | +0.5 | +1.3 | −0.3 |
| Iceland | E | 1.79 → 1.57 | −3.4 | +6.8 | +1.5 | −1.8 | −2.7 | +0.7 | +0.7 | +0.7 | +5.8 | −3.0 |
| Kazakhstan |  | 2.91 → 2.80 | +8.5 | +3.6 | +0.7 | +0.7 | +4.1 | +2.3 | +2.2 | +2.3 | +9.5 | −2.5 |
| Finland | E | 1.35 → 1.26 | −5.6 | +2.2 | +24.5 | +5.7 | +8.4 | +7.1 | +6.8 | +6.8 | +9.2 | +5.1 |
| Puerto Rico | L | 1.00 → 0.92 | −10.6 | +2.9 | +29.9 | +4.7 | +9.3 | +7.4 | +7.8 | +7.4 | +1.6 | +11.9 |

Baselines as in Table 1.

**Table S5.**
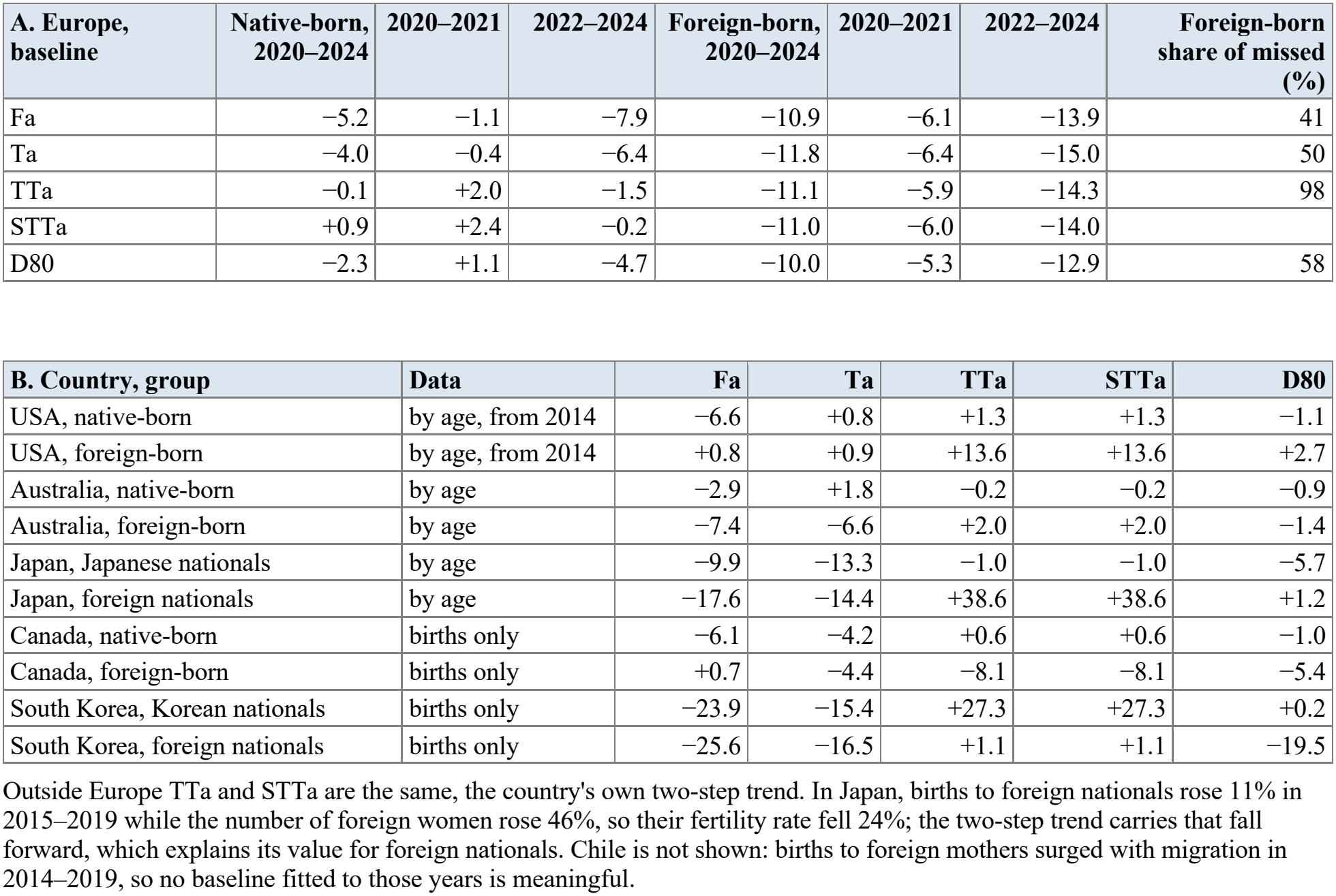
Births to native-born and foreign-born mothers, difference from expected in percent. Panel A: 23 European countries pooled, fitted by Poisson regression for each age group with women of each origin as the exposure; the last column is the share of missed births that were to foreign-born mothers, where both groups were below expected. Panel B: countries outside Europe, 2020–2024 (Australia and Canada to 2022), by age group where women of each origin exist and from births alone otherwise.

| **A. Europe, baseline** | **Native-born, 2020–2024** | **2020–2021** | **2022–2024** | **Foreign-born, 2020–2024** | **2020–2021** | **2022–2024** | **Foreign-born share of missed (%)** |
|---|---|---|---|---|---|---|---|
| Fa | −5.2 | −1.1 | −7.9 | −10.9 | −6.1 | −13.9 | 41 |
| Ta | −4.0 | −0.4 | −6.4 | −11.8 | −6.4 | −15.0 | 50 |
| TTa | −0.1 | +2.0 | −1.5 | −11.1 | −5.9 | −14.3 | 98 |
| STTa | +0.9 | +2.4 | −0.2 | −11.0 | −6.0 | −14.0 |  |
| D80 | −2.3 | +1.1 | −4.7 | −10.0 | −5.3 | −12.9 | 58 |
| **B. Country, group** | **Data** | **Fa** | **Ta** | **TTa** | **STTa** | **D80** |  |
| USA, native-born | by age, from 2014 | −6.6 | +0.8 | +1.3 | +1.3 | −1.1 |  |
| USA, foreign-born | by age, from 2014 | +0.8 | +0.9 | +13.6 | +13.6 | +2.7 |  |
| Australia, native-born | by age | −2.9 | +1.8 | −0.2 | −0.2 | −0.9 |  |
| Australia, foreign-born | by age | −7.4 | −6.6 | +2.0 | +2.0 | −1.4 |  |
| Japan, Japanese nationals | by age | −9.9 | −13.3 | −1.0 | −1.0 | −5.7 |  |
| Japan, foreign nationals | by age | −17.6 | −14.4 | +38.6 | +38.6 | +1.2 |  |
| Canada, native-born | births only | −6.1 | −4.2 | +0.6 | +0.6 | −1.0 |  |
| Canada, foreign-born | births only | +0.7 | −4.4 | −8.1 | −8.1 | −5.4 |  |
| South Korea, Korean nationals | births only | −23.9 | −15.4 | +27.3 | +27.3 | +0.2 |  |
| South Korea, foreign nationals | births only | −25.6 | −16.5 | +1.1 | +1.1 | −19.5 |  |

Outside Europe TTa and STTa are the same, the country's own two-step trend. In Japan, births to foreign nationals rose 11% in 2015–2019 while the number of foreign women rose 46%, so their fertility rate fell 24%; the two-step trend carries that fall forward, which explains its value for foreign nationals. Chile is not shown: births to foreign mothers surged with migration in 2014–2019, so no baseline fitted to those years is meaningful.

**Table S6.** Correlation across countries of the median difference of the seven baselines (births adjusted for women by age, as in Table 2) with GDP per capita and with the scores of the World Happiness Report (life evaluation, on a scale of 0 to 10, and social support, the share of people with someone to count on): Pearson r and Spearman rho, each with its p value in brackets, for 2020–2024 and for the two periods. A positive correlation means smaller shortfalls in richer countries, happier countries or countries with better social support. n, number of countries with data: Taiwan from the IMF; Réunion and French Guiana from INSEE, nominal only; Cuba has no PPP values and nominal values only to 2020; the World Happiness Report does not cover Cuba, French Guiana, Puerto Rico and Réunion, has no social support score for Qatar in 2019 and does not cover Qatar in 2024.

| **Variable** | **n** | **2020–2024: r (p)** | **rho (p)** | **2020–2021: r (p)** | **rho (p)** | **2022–2024: r (p)** | **rho (p)** |
|---|---|---|---|---|---|---|---|
| GDP per capita in 2019, nominal | 54 | 0.29 (0.03) | 0.30 (0.03) | 0.30 (0.03) | 0.36 (0.008) | 0.27 (0.05) | 0.27 (0.05) |
| GDP per capita in 2019, PPP | 51 | 0.21 (0.14) | 0.24 (0.09) | 0.25 (0.08) | 0.32 (0.02) | 0.18 (0.22) | 0.21 (0.14) |
| GDP per capita, mean of 2020–2024, nominal | 53 | 0.30 (0.03) | 0.30 (0.03) | 0.30 (0.03) | 0.34 (0.01) | 0.28 (0.04) | 0.28 (0.04) |
| GDP per capita, mean of 2020–2024, PPP | 51 | 0.23 (0.10) | 0.25 (0.08) | 0.27 (0.06) | 0.32 (0.02) | 0.20 (0.16) | 0.22 (0.12) |
| Change in GDP per capita, 2019 to 2024, nominal | 53 | −0.07 (0.61) | −0.03 (0.86) | −0.01 (0.92) | 0.06 (0.67) | −0.09 (0.50) | −0.06 (0.67) |
| Change in GDP per capita, 2019 to 2024, PPP | 51 | 0.15 (0.30) | 0.11 (0.46) | 0.07 (0.63) | 0.07 (0.63) | 0.17 (0.24) | 0.09 (0.52) |
| Change in GDP per capita, 2019 to 2024, constant prices | 54 | 0.03 (0.83) | 0.05 (0.71) | −0.03 (0.85) | 0.00 (0.97) | 0.05 (0.73) | 0.05 (0.70) |
| World Happiness Report 2019, life evaluation score | 50 | 0.34 (0.02) | 0.29 (0.04) | 0.34 (0.02) | 0.31 (0.03) | 0.31 (0.03) | 0.27 (0.06) |
| World Happiness Report 2019, social support score | 49 | 0.36 (0.01) | 0.45 (0.001) | 0.39 (0.005) | 0.53 (<0.001) | 0.32 (0.03) | 0.42 (0.003) |
| World Happiness Report 2024, life evaluation score | 49 | 0.33 (0.02) | 0.25 (0.09) | 0.42 (0.003) | 0.30 (0.04) | 0.28 (0.05) | 0.21 (0.15) |
| World Happiness Report 2024, social support score | 49 | 0.31 (0.03) | 0.20 (0.16) | 0.48 (<0.001) | 0.38 (0.007) | 0.21 (0.15) | 0.15 (0.31) |

**Figure S2.**
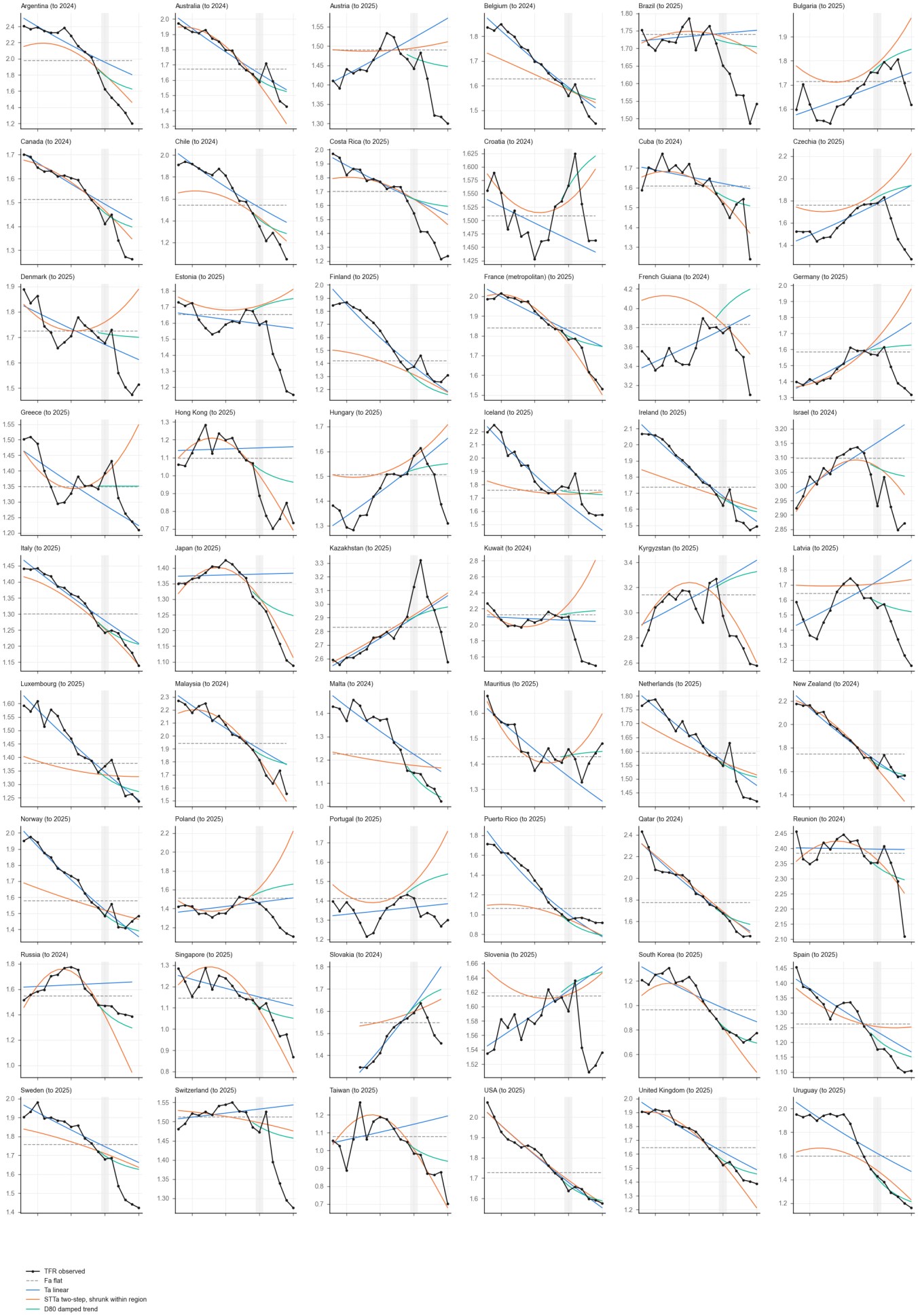
Total fertility rate of each country (children per woman, census breaks removed), observed (black) and expected under four of the baselines fitted to 2008–2019 (Slovakia 2012–2019). Each panel has its own vertical scale, and the grey band marks 2020.

**Figure S3.**
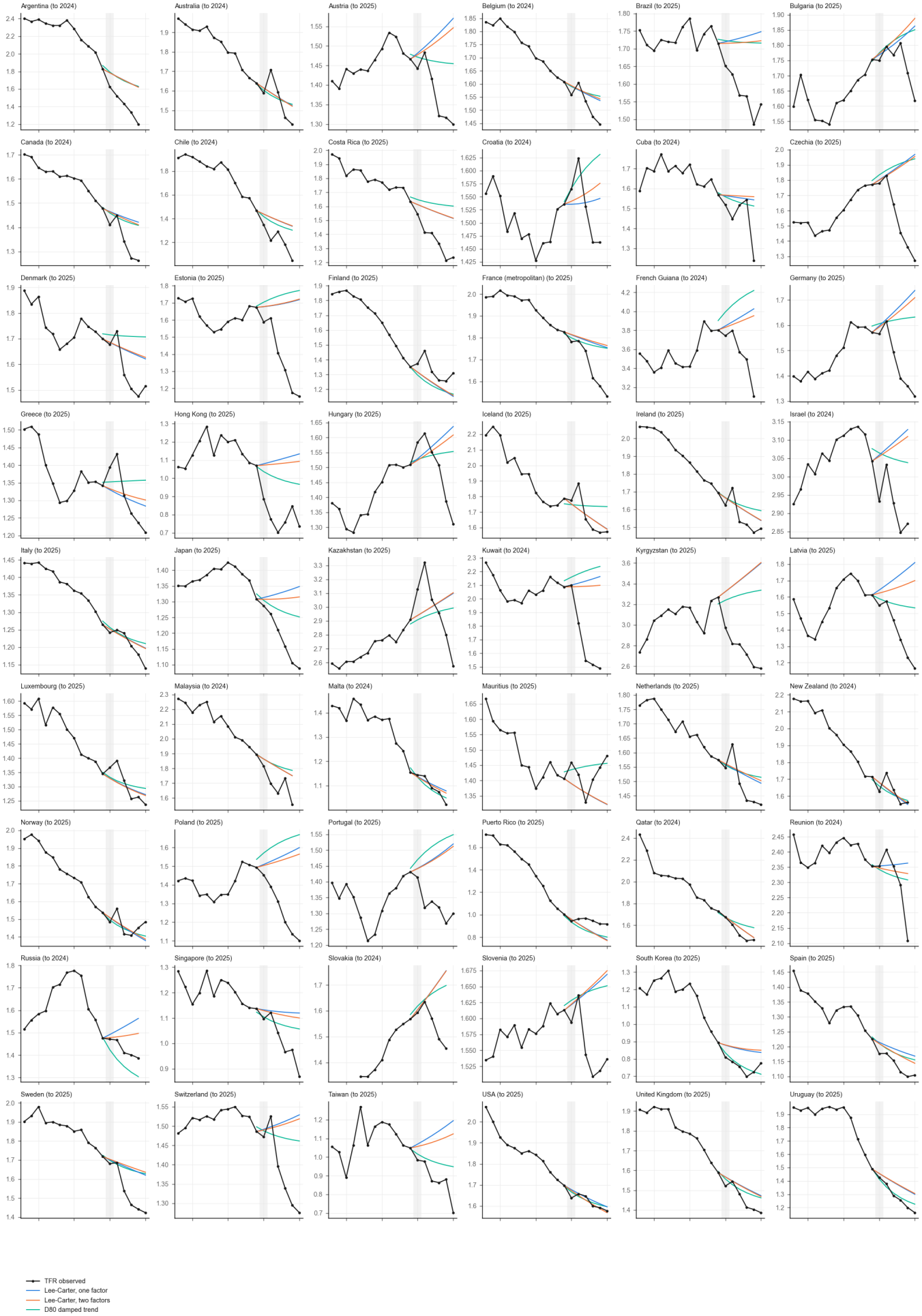
Total fertility rate of each country (children per woman, census breaks removed), observed (black) and expected under Lee-Carter with one and two factors and under D80. Lee-Carter starts from the observed rates of 2019, and D80 from the line through 2015–2019. Each panel has its own vertical scale, and the grey band marks 2020.

**Figure S4.**
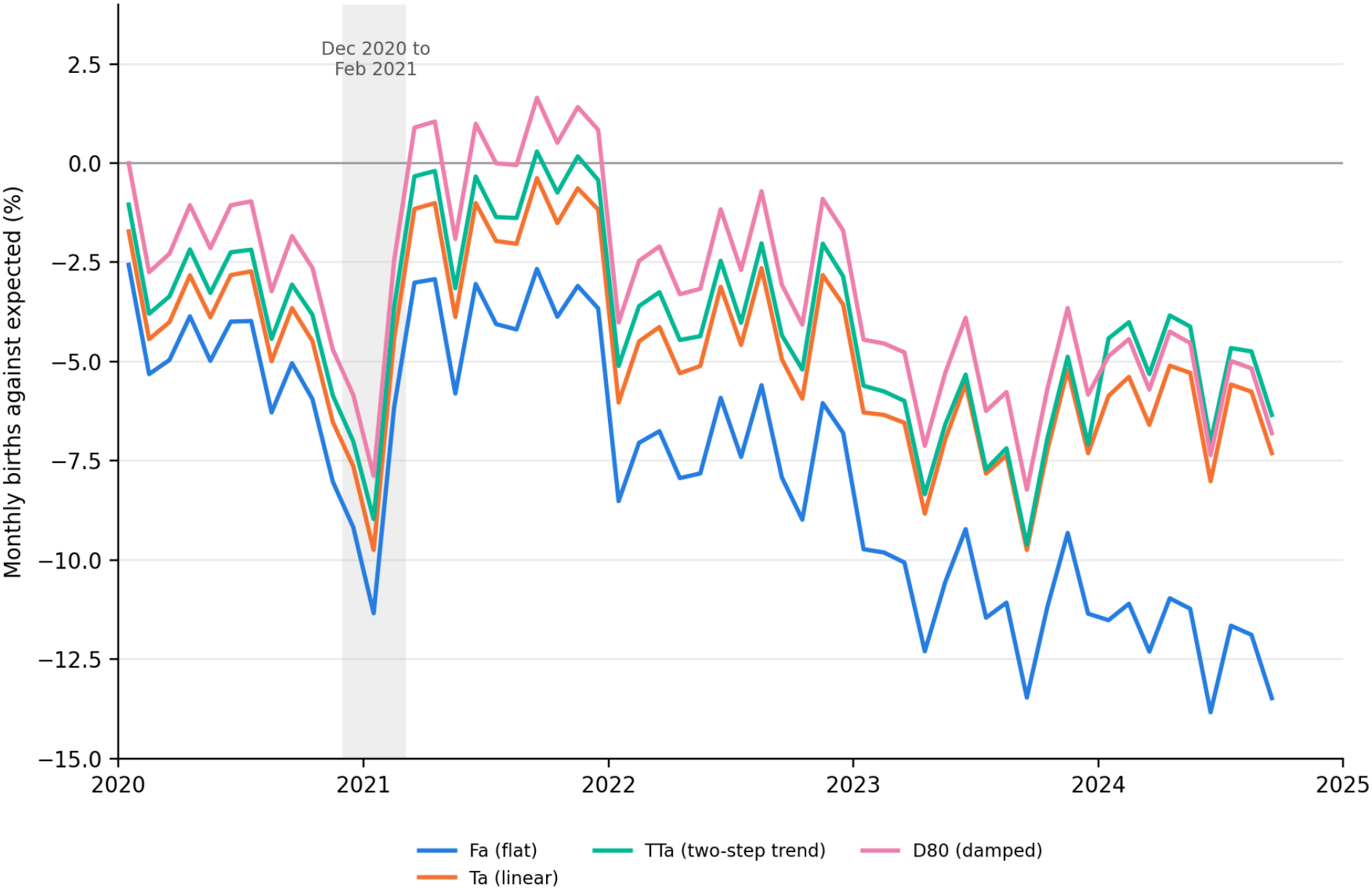
Monthly births in the 34 countries with monthly data by date of birth: difference between observed and expected births, in percent, for four baselines, with a seasonal index from 2010–2019. All 34 countries have final monthly data to December 2022, 33 in 2023 and 30 from January to September 2024, where the lines stop. The grey band marks December 2020 to February 2021, when the births conceived in the first lockdowns were born.

**Figure S5.**
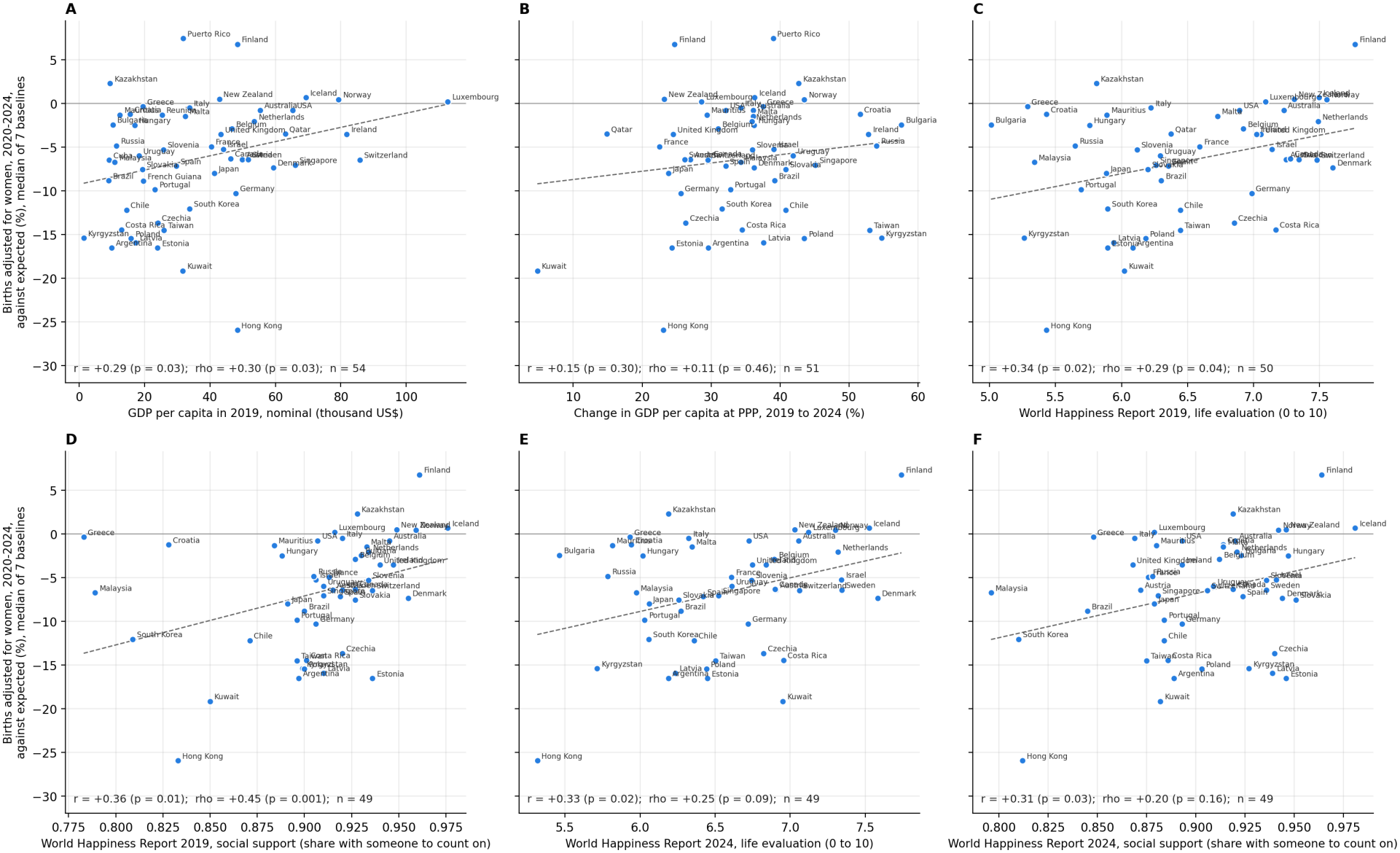
Median difference of the seven baselines for births adjusted for women, 2020–2024, against (A) nominal GDP per capita in 2019, (B) the change in GDP per capita at PPP from 2019 to 2024, (C, D) the life evaluation score and the social support score of the World Happiness Report 2019, and (E, F) the same scores of the World Happiness Report 2024. Each dot is a country and the dashed line is the least-squares line; the correlations written in each panel are those of Supplementary Table S6.

